# Organ-specific vulnerability precedes the clinical onset of type 2 diabetes

**DOI:** 10.64898/2026.12.25.26371484

**Authors:** Polina Lipaeva, Tin Pang, Leontine Sandforth, Andreas Fritsche, Agnese Petrera, Stefanie Hauck, Sandra Trenkamp, Yurong Cheng, Oana Patricia Zaharia, Kálmán Bódis, Sabrina Schlesinger, Oliver Kuß, Karin Jandeleit-Dahm, Gidon Bönhof, Rainer Guthoff, GDS study group, PLIS study group, Matthias Blüher, Michael Stumvoll, Nikolaos Perakakis, Peter Schwarz, Jochen Seißler, Stefan Bornstein, Hans Hauner, Stefan Kabisch, Svenja Meyhöfer, Sebastian Meyhöfer, Stefan Kopf, Peter Nawroth, Zoltan Kender, Martin Heni, Knut Mai, Julia Szendroedi, Hubert Preißl, Annette Schürmann, Tim Julius Schulz, Michele Solimena, Martin Hrabě de Angelis, Reiner Jumpertz-von Schwartzenberg, Daniel Doerr, Christian Herder, Robert Wagner, Andreas Birkenfeld, Michael Roden

## Abstract

Type 2 diabetes (T2D) is a heterogeneous multisystemic disease^1–4^ and routinely available clinical variables neither fully capture its underlying biological diversity nor reliably identify individuals at excess risk of specific complications^5^. Using blood-based proteomics we detected molecular clusters among 809 individuals with recent-onset T2D in the German Diabetes Study (GDS). Unsupervised network-based clustering revealed nine clusters, four of which exhibiting strong risk for distinct complications (nephropathy, cardiovascular disease, steatotic liver diseases (SLD), neuropathy). Application of the discovery-derived cluster definitions to a German cohort of 812 individuals with prediabetes (PLIS) and a population-based cohort (UK Biobank, 42,920 individuals) showed concordant patterns of long-term outcomes, suggesting that the molecular heterogeneity associated with T2D extends beyond diabetes itself. Notably, the cluster with strongest risk for SLD was also associated with 2.8- and 2.4-fold adjusted risks of T2D incidence among individuals with prediabetes and without diabetes at baseline, respectively, supporting the presence of molecular heterogeneity before disease onset.

---

*Type 2 diabetes* (T2D) is a prevalent condition that affects nearly 600 million adults globally, accounting for over 11% of individuals aged 20 to 79 years, with the numbers steadily increasing^6^. It is a heterogeneous systemic metabolic disorder leading to a broad spectrum of comorbidities and diabetes-associated complications^1–4^. Recent studies addressed heterogeneity by proposing approaches that characterize disease variation along complementary dimensions, ranging from stratification strategies defining discrete clusters to continuous representations of phenotypic variation^5,7–9^. Some approaches are based on clinical variables assessed at diabetes diagnosis^10^, whereas others use genetic markers^11^, with one recent study integrating a broad range of demographic, clinical and biomarker data derived from population-based electronic health records^12^. Among the data-driven approaches to T2D subclassification, the clinical stratification introduced by Ahlqvist *et al.* is the most widely replicated^12^. Despite its growing popularity, there is a tension between the promise of defining robust endotypes with stabilizing risk prediction and the delivery of these goals in clinical translation^13^. This discrepancy may stem partly from the limited number of clinical variables underlying cluster prediction. On the other hand, blood proteomics offers thousands of protein measurements, which have great potential to explain the heterogeneity of metabolic diseases^14–16^. Whether *de novo* blood proteomic endotyping can resolve organ-specific complication biology beyond established clinical subgroups remains unclear.

Here we stratified individuals with T2D from the prospective German Diabetes Study (GDS) using network-based *de novo* clustering on serum proteomic signatures. We then validated these clusters in two distinct cohorts, thereby comprising the full spectrum of glycemia: a prediabetes cohort and a population-based cohort.

## Results

### Proteome-based *de novo* clusters

We profiled the blood proteome of 809 individuals with newly diagnosed T2D as well as 263 individuals without diabetes from the GDS cohort using the OlinkExplore 3072 panel from Olink Proteomics leading to 2,886 proteins. To examine the relationship between proteomic variation and clinical phenotypes, we visualized the first two dimensions of PaCMAP embedding of the blood proteome (Suppl. Fig. 1). Individuals with and without T2D did not form a clear separation in the proteomic space (Suppl. Fig. 1a). Instead, clinically relevant characteristics varied continuously across the embedding (Suppl. Fig. 1). This indicates that the blood proteome embodies a continuum of metabolic and clinical states that obfuscate the separation between people with and without T2D. This observation motivated us to investigate whether distinct molecular subgroups could be identified within this proteomic landscape.

We applied network-based clustering to the serum proteome of individuals with T2D and assessed clustering reproducibility across a range of resolution parameters, which control the granularity of the resulting clusters, using repeated clustering and the *adjusted Rand index* (ARI). The highest reproducibility was achieved at a resolution of 1.1 (mean ARI, 0.55±0.07; Suppl. Fig. 2; Suppl. Fig. 3).

*De novo* clustering revealed nine clusters that occupy distinct regions in the reduced-dimensional proteomic space (Suppl. Fig. 1b). We subsequently annotated the clusters according to their distinctive clinical and molecular characteristics, resulting in the cluster designations described in Table 1.

**Table 1.**
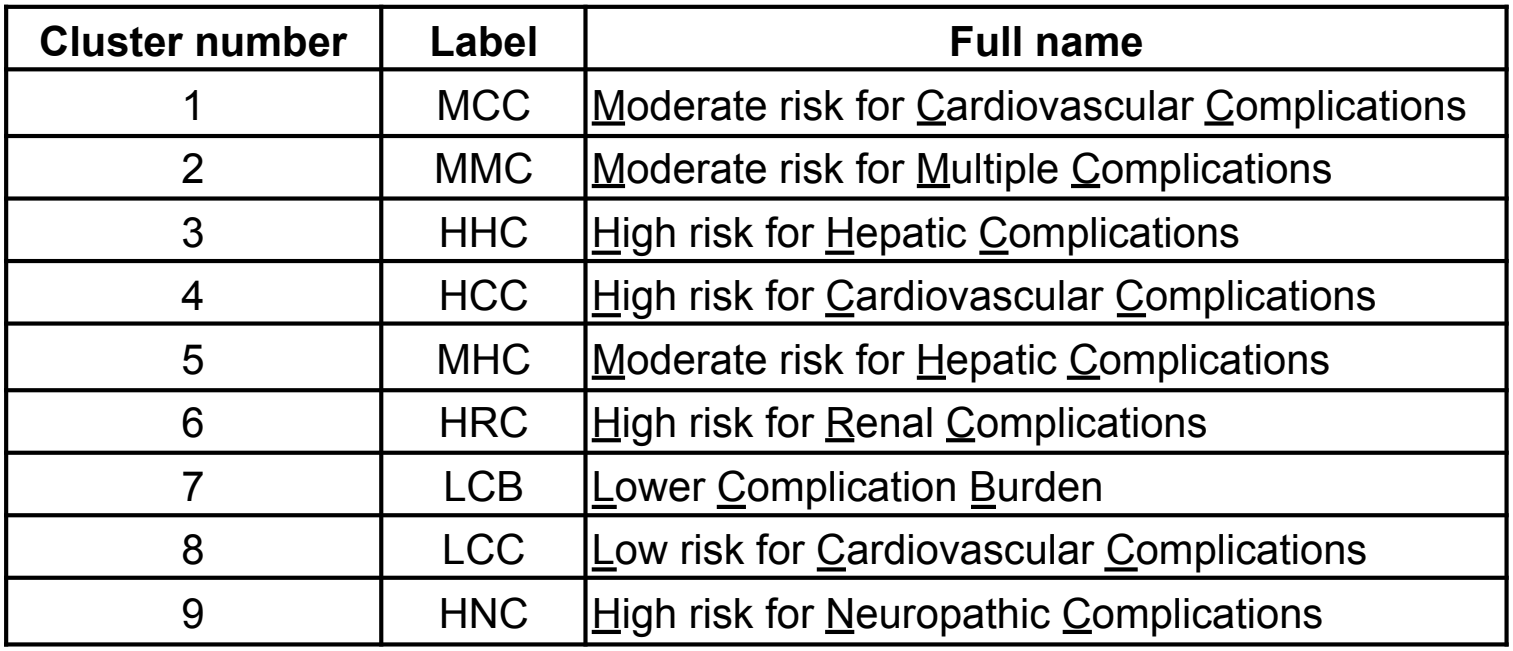
Labelling of the *de novo* clusters.

| **Cluster number** | **Label** | **Full name** |
|---|---|---|
| 1 | MCC | Moderate risk for Cardiovascular Complications |
| 2 | MMC | Moderate risk for Multiple Complications |
| 3 | HHC | High risk for Hepatic Complications |
| 4 | HCC | High risk for Cardiovascular Complications |
| 5 | MHC | Moderate risk for Hepatic Complications |
| 6 | HRC | High risk for Renal Complications |
| 7 | LCB | Lower Complication Burden |
| 8 | LCC | Low risk for Cardiovascular Complications |
| 9 | HNC | High risk for Neuropathic Complications |

The largest clusters were *Moderate risk for Cardiovascular Complications* (MCC), High risk for *Hepatic Complications* (HCC), *High risk for Renal Complications* (HRC), and *Low risk for Cardiovascular Complications* (LCC), each constituting more than 10% of the study population (Figs. 1a-b). Cluster sex distributions were broadly comparable, with the largest difference observed in HRC, which included ∼4% more men than women (Fig. 1b).

**Figure 1.**
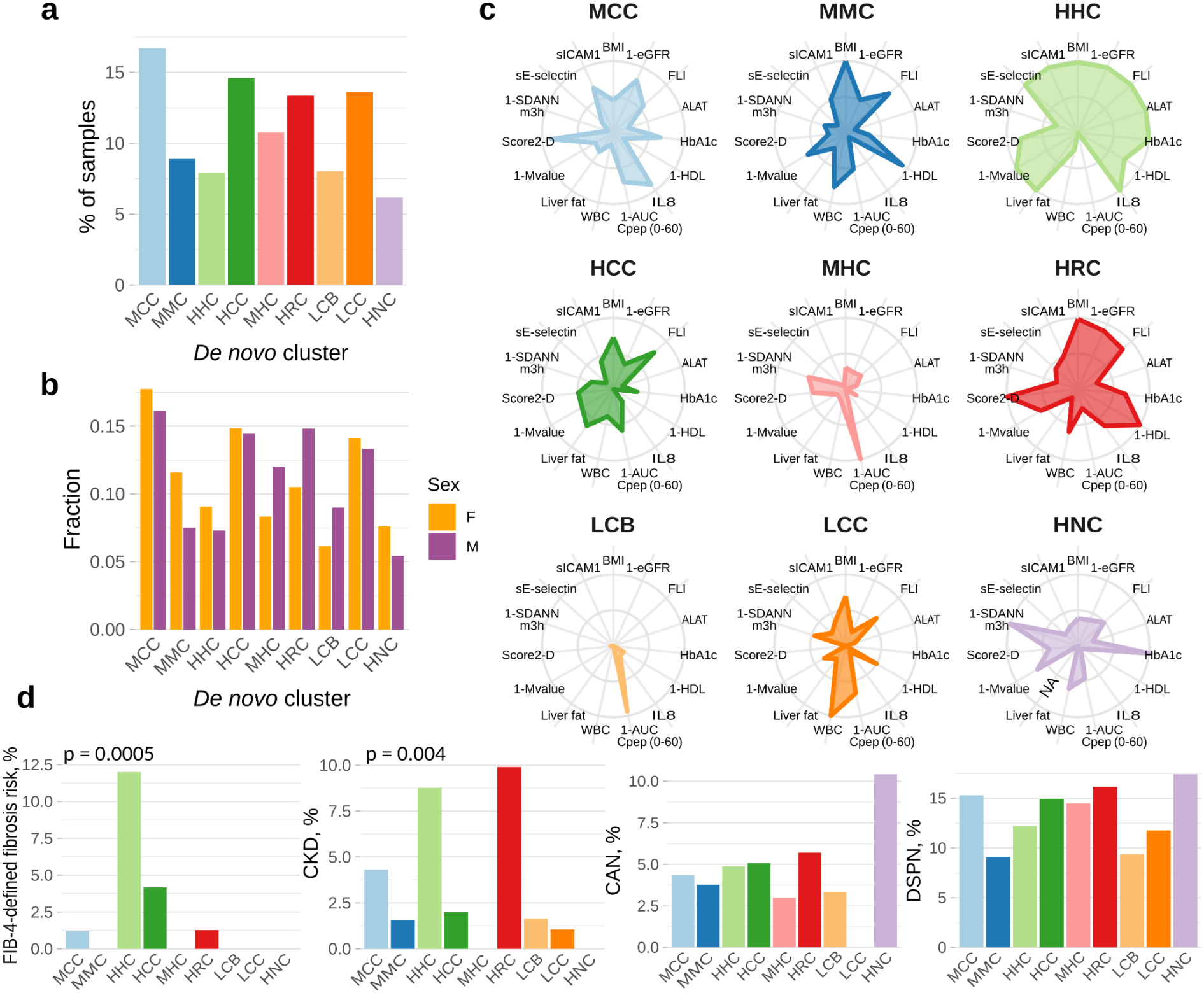
Cluster-specific baseline characteristics of individuals with T2D in the GDS cohort (n=809). (**a**) Distribution of T2D individuals in the clusters; (**b**) Sex distribution in the clusters; (**c**) Radar plots with mix-max scaling of the median values of the variables. The M-value, eGFR, AUC of C-peptide (0-60), HDL and SDANN-m3h values were inverted so that all variables displayed have the same direction, i.e. higher values indicating more unfavourable risk factor levels; (**d**) Distribution of complications among *de novo* clusters at baseline; p-values are from Fisher’s exact test for categorical variables. eGFR – estimated glomerular filtration rate; FLI – fatty liver index; ALAT – alanin-aminotransferase; HDL – high-density lipoprotein; AUC Cpep (0-60) – area under the curve for C-peptide released in the first 60 min; WBC – white blood cells; SDANN m3h – standard deviation of the average NN intervals (mean of 3 hours); Score2-D – SCORE2-Diabetes; CKD – chronic kidney disease, CAN – cardiac autonomic neuropathy, DSPN – distal sensorimotor polyneuropathy.

Clinical characterization of the proteomic clusters revealed marked differences in metabolic and clinical profiles. Clusters HRC and *High risk for Hepatic Complications* (HHC) displayed the highest burden of adverse metabolic features, whereas cluster *Lower Complication Burden* (LCB) and *Moderate risk for Hepatic Complications* (MHC) showed more favorable baseline profiles (Fig. 1c). Consistently, the cardiovascular SCORE2-Diabetes risk scores were highest in clusters HRC, HHC, and MCC and lowest in the clusters LCB and LCC. Cluster HHC exhibited a distinct liver-associated phenotype, characterized by higher *alanine aminotransferase* (ALAT), higher liver lipid content, and higher *fatty liver index* (FLI). HRC and HHC showed the lowest clamp-derived M-values, indicating severe insulin resistance (Fig. 1c).

The baseline prevalence of complications also differed across clusters (Fig. 1d, Suppl. Table 1). FIB-4-defined fibrosis risk and *chronic kidney disease* (CKD) showed clear variability between clusters (Fisher’s exact test p=0.004 and p=0.0005, respectively) with the highest prevalence of CKD observed in HRC (9.9%, n=10) and risk of advanced liver fibrosis in HHC (12.0%, n=6). *Cardiac autonomic neuropathy* (CAN) was most frequent in cluster *High risk for Neuropathic Complications* (HNC; 10.4%, n=5).

### Proteomic clusters predict divergent trajectories of diabetes-related complications

We next investigated whether these proteomic clusters were associated with the future development of diabetes-related complications during follow-up. Kaplan–Meier analyses revealed distinct complication trajectories across clusters, with HRC showing highest incidence of CKD (Fig. 2a, log-rank p=1.8e-06), HHC showing the highest risk of advanced liver fibrosis (Fig. 2b, log-rank p=4.7e-04), HNC showing the highest incidence of DSPN (Fig. 2c, log-rank p=1.7e-04) and CAN (Suppl. Fig. 4, log-rank p=0.009), and HCC showing the highest incidence of two-point major adverse cardiovascular events (MACE2; Fig. 2d, log-rank p=0.036).

**Figure 2.**
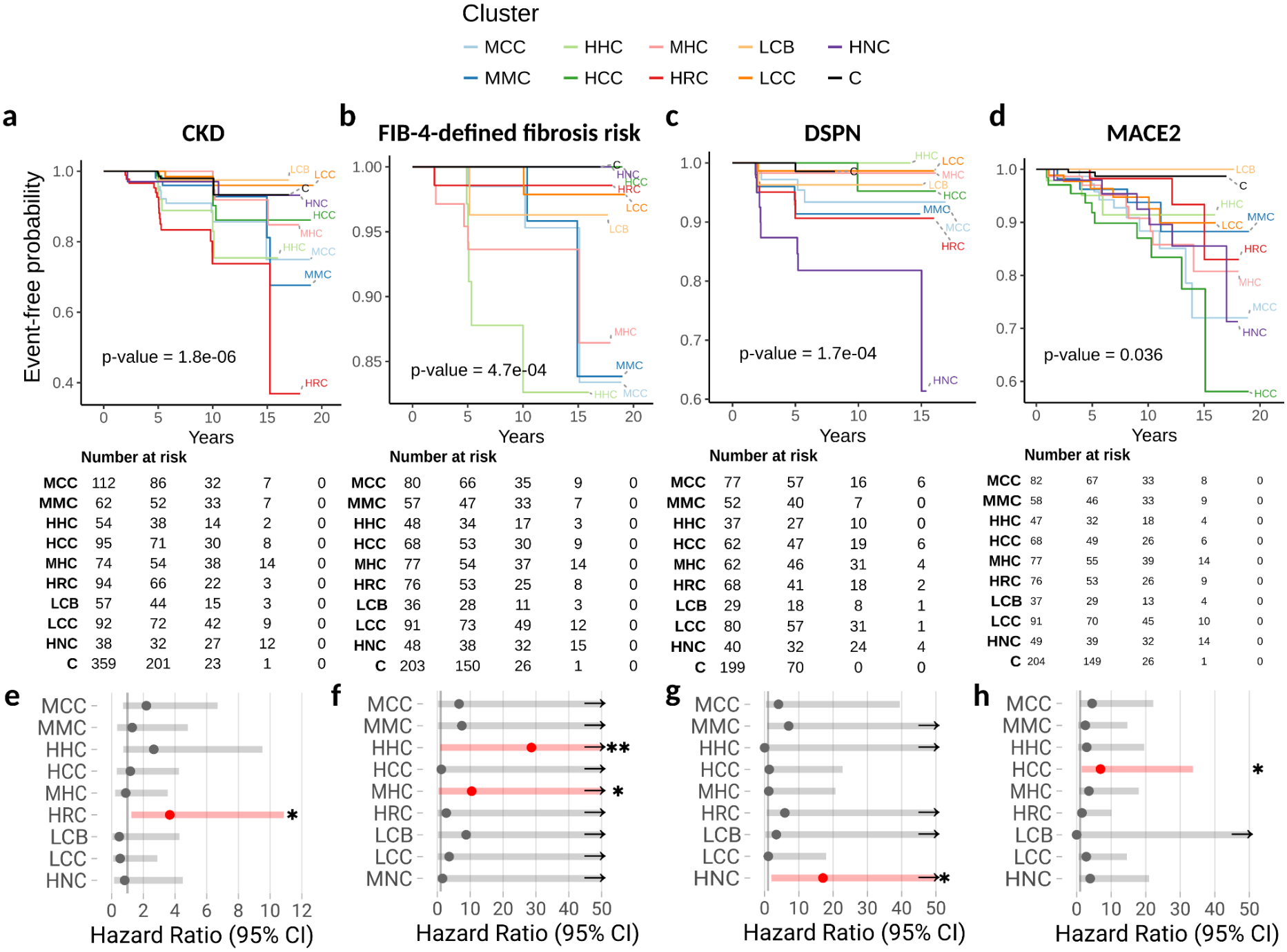
Survival analysis of adverse clinical outcomes (CKD, FIB-4-defined fibrosis risk, DSPN, MACE2) by *de novo* clusters in the GDS cohort. (**a**,**b**,**c**,**d**) Kaplan-Meier plots for CKD, risk of advanced liver fibrosis, DSPN, MACE2, respectively. P-values are from the log-rank test; (**e**,**f**,**g**,**h**) Cox proportional hazard regression for CKD, risk of advanced liver fibrosis, DSPN, MACE2, respectively. All models were adjusted for age, sex, BMI, HbA1c. The model with severe CVD was additionally adjusted for lipid lowering medications. The reference group in the Cox regression is participants without T2D; CKD – chronic kidney disease, DSPN – distal sensorimotor polyneuropathy; C – group of participants without T2D; *** adj. p ≤0.001, ** adj. p ≤0.01, * adj. p ≤0.05 (Wald test).

In multivariable Cox regression models adjusted for age, sex, BMI, HbA1c, and lipid-lowering medications (the latter only in the case of MACE2), cluster membership remained associated with these outcomes (Fig. 2e-h, Suppl. Table 2). Compared to individuals without T2D, HHC displayed the highest hazard of FIB-4 score >2.67, indicating high risk of advanced liver fibrosis (HR 28.62; 95% CI, 2.63-not estimable; p=0.003); HRC showed increased risk of CKD (HR 3.67; 95% CI, 1.24-10.86; p=0.019); HCC was associated with MACE2 (HR 6.90; 95% CI, 1.41-33.68; p=0.017); HNC showed the highest risk of DSPN and CAN (HR 17.03; 95% CI, 1.97-147.59; p=0.010 and HR 18.30; 95% CI, 1.71-not estimable; p=0.013, respectively; Fig. 2c and Suppl. Table 2). MHC displayed an increased risk of advanced liver fibrosis (HR 10.44; 95% CI 1.05-not estimable; p=0.044).

### Proteomic endotypes show partial correspondence with phenomic diabetes subgroups

The phenomic Ahlqvist classification based on five clinical parameters comprises four major T2D subgroups—*severe insulin-deficient diabetes* (SIDD), *severe insulin-resistant diabetes* (SIRD), *mild obesity-related diabetes* (MOD) and *mild age-related diabetes* (MARD)^10,17^. Comparison of the distribution of these subgroups with the proteomic clusters revealed only partial correspondence between the clinical and proteomic classifications, with no more than 22% of individuals within any phenomic cluster assigned to a single proteomic cluster (Suppl. Fig. 5a). MARD displayed the highest representation in LCB and MCC, whereas MOD in LCC and cluster *Moderate risk for Multiple Complications* (MMC). SIDD individuals were broadly distributed across the proteomic endotypes, with no significant pairwise differences in their representation. SIRD was least represented in LCB and MHC, with the remaining 94% distributed across the other proteomic endotypes. Representation was highest in HHC and HRC, both of which showed significantly higher SIRD representation than LCB in pairwise Fisher’s exact test (Suppl. Fig. 5b).

### Proteomic clusters capture complementary information on complication risk beyond phenomic T2D subtypes

We next compared the predictive value between proteomic and phenomic Ahlqvist diabetes clusters. The analysis was restricted to individuals with complete clinical measurements required for phenomic cluster assignment (n=681). First, to assess whether proteomic clusters provide additional information beyond clinical covariates and phenomic subtypes, we ran the *likelihood ratio test* (LRT) comparing a null model with sex, age, BMI, HbA1c, clinical subtypes with an alternative model that additionally included proteomic cluster assignments. Adding proteomic clusters improved model fit of CKD, risk of advanced liver fibrosis, DSPN, and CAN (χ2(3)=19.4, 21.0, 22.2, 15.9; p=0.013, 0.007, 0.005, 0.044, respectively; Suppl. Table 3).

Next, to estimate which classification better discriminates future event cases from non-cases we calculated Harrell’s C-index. Proteomic clusters outperformed clinical diabetes subgroups in the case of predicting risk of advanced liver fibrosis (ΔC-index = 0.111, 95% CI 0.002-0.220, p=0.045) and DSPN (ΔC-index = 0.15, 95% CI 0.008-0.292, p=0.039; Suppl. Table 3), whereas C-indices for the rest of assessed endpoints (CKD, MACE2, retinopathy, CAN) did not show significant difference with clinical subgroups, although all being numerically higher for proteomic clusters (Suppl. Table 3).

### Proteomic clusters are reproducible in individuals with prediabetes

We assessed whether a classifier derived from the discovery cohort could also stratify individuals with prediabetes. We therefore used the proteomics data to train a XGBoost classifier on the GDS cohort and subsequently applied it to corresponding measurements from participants in the *Prediabetes Lifestyle Intervention Study* (PLIS, n=812). The distribution of individuals across the clusters in PLIS was similar to that observed in GDS, with MCC, HCC, HRC, and LCC comprising the largest clusters (each >10%; Suppl. Fig. 7). After cohort-specific standardization, cluster-associated patterns of clinical parameters in PLIS were consistent with those observed in GDS (Suppl. Fig. 8). HHC and HRC displayed the greatest burden of adverse metabolic characteristics with HHC demonstrating the highest median levels of FLI, ALAT, *aspartate-aminotransferase* (ASAT) and *gamma-glutamyltransferase* (GGT; Suppl. Fig. 6a) and the highest prevalence of people with risk of MASL at baseline (92.7%; Suppl. Fig. 6b). HRC exhibited the lowest median eGFR level and the highest prevalence of CKD at baseline (3.6%).

Importantly, cluster assignment also identified distinct prospective disease trajectories in PLIS. During longitudinal observation, HHC was associated with the highest incidence of T2D with a 2.8-fold higher risk than MCC after adjustment for sex, age, BMI and HbA1c (95% CI, 1.62-5.03; p=4.1e-04; Fig. 3a,c). HRC demonstrated the highest risks of incident CKD after adjustment for sex, age, BMI, HbA1c, and eGFR at baseline (HR 10.65; 95% CI, 1.35-83.83; p=0.025; Fig. 3b,d; HCC as a reference cluster). No CKD events occurred during follow-up in MHC or HNC.

**Figure 3.**
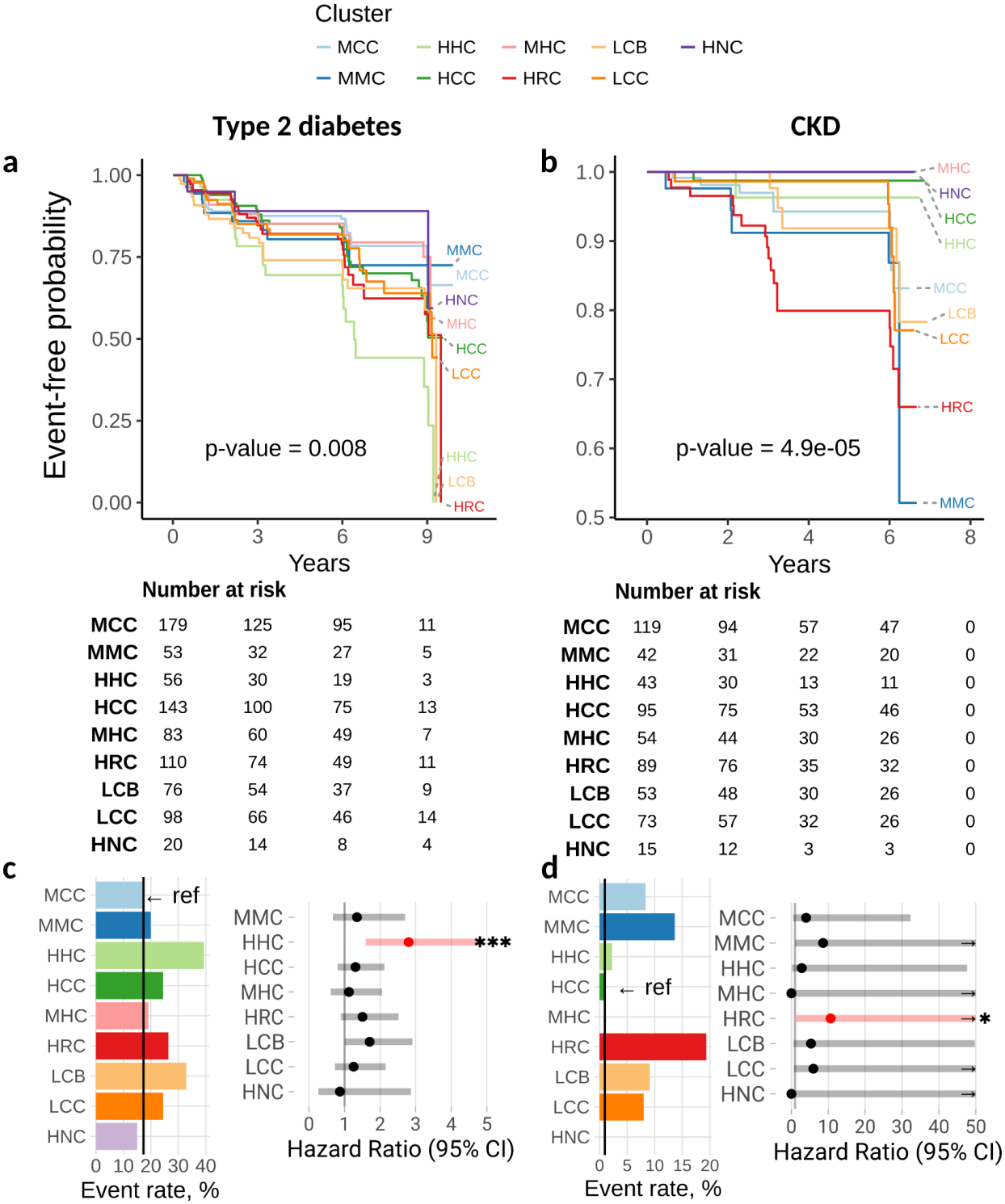
Survival analysis of adverse clinical outcomes (incidents of T2D and CKD) by predicted clusters in the PLIS cohort. (**a**, **b**) Kaplan-Meier plots for T2D incidence and CKD, respectively; p-values are from the log-rank test. (**c**, **d**) Event rate in the follow-up and Cox proportional hazard regression for T2D incidence (adjusted for sex, age, BMI and HbA1c) and CKD (adjusted for sex, age, BMI and HbA1c, and eGFR), respectively. The reference group (ref) in the Cox regression was defined as a cluster with the lowest event rate that contained at least one event and comprised more than 5% of the total number of samples (cluster MCC for T2D incidence and cluster HCC for CKD); *** adj. p ≤0.001, ** adj. p ≤0.01, * adj. p ≤0.05 (Wald test).

### Proteomic clusters are also present in a population-based cohort

We investigated the generalizability of the proteomic clusters and further applied our classifier to individuals from the population-based UK Biobank, independent of their diabetes status. The distribution of individuals across the nine clusters was consistent with that observed in GDS and PLIS (Suppl. Fig. 7). Notably, within the UK Biobank cohort, HHC and HRC were enriched for individuals with prediabetes or T2D (Suppl. Fig. 9a). Consistent with the GDS and PLIS cohorts, HHC and HRC showed the greatest burden of adverse clinical characteristics, whereas LCB and MHC displayed the most favorable baseline profiles (Suppl. Fig. 9b, Suppl. Fig. 8). HHC had the highest prevalence of MASL (0.5%) and progressive MASLD (9.2%) at baseline; whereas HRC had the highest prevalence of kidney disease (1.2%). Retinopathy was most frequent in HRC and HNC (0.34 and 0.33%, respectively; Suppl. Fig. 9c).

Survival analyses in UK Biobank demonstrated distinct disease trajectories across the proteomic clusters (Fig. 4, 5). HHC showed the highest hazard of T2D incidence after adjustment for baseline age, sex, BMI, HbA1c, with a 2.4-fold higher hazard compared with LCB (HR 2.42; 95% CI, 1.95-3.20; p=3.1e-10; Fig. 4a,d). HRC demonstrated the highest hazard of kidney disease after adjustment for baseline age, sex, BMI, HbA1c, and eGFR (HR 1.83; 95% CI, 1.37-2.44; p=3.9e-05; Fig. 4b,e), whereas LCB showed the lowest event rate. HHC and HNC showed the highest incidence of retinopathy, with HNC demonstrating the highest hazard compared with LCB after adjustment for baseline age, sex, BMI, and HbA1c (HR 3.75; 95% CI 1.15-12.21; p=0.028; Fig. 4c,f). HHC also exhibited the highest hazard of liver-related outcomes, including MASL (HR 3.73; 95% CI, 2.12-6.55; p=4.7e-06; adjusted for baseline age, sex, BMI, HbA1c, and FLI; Fig. 4g,j) and progressive MASLD (HR 4.36; 95% CI, 2.02-9.41; p=1.8e-04; adjusted for baseline age, sex, BMI, HbA1c and FIB-4; Fig. 4h,k). Notably, MHC displayed elevated hazard of MASL (HR 1.90; 95% CI, 1.06-3.40; p=0.030; adjusted for baseline age, sex, BMI, HbA1c, and FLI; Fig. 4g,j), but showed the lowest event rate of progressive MASLD (Fig. 4h,k). HRC, HHC, HCC and MCC showed a higher hazard of DSPN incidence (adjusted for age, sex, BMI, and HbA1c; Fig. 4i,l) compared with MMC, which had the lowest event rate.

**Figure 4.**
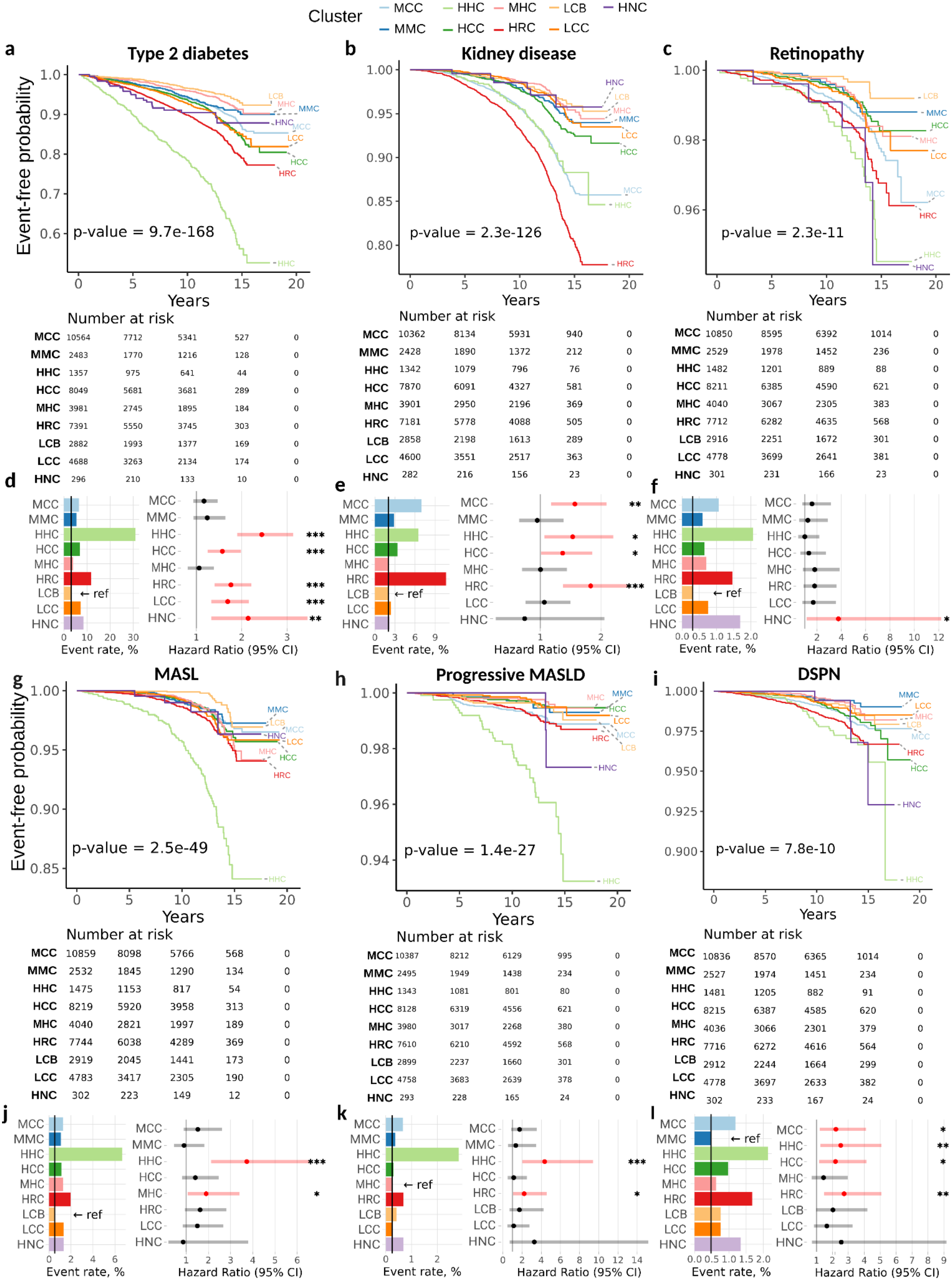
Survival analysis of adverse clinical outcomes by predicted clusters in the UK Biobank. (**a-c, g-i**) Kaplan-Meier plots for T2D incidence, kidney disease, retinopathy, MASL, progressive MASLD, and DSPN, respectively; p-values are from the log-rank test. (**d-f, j-l**) Event rate and Cox proportional hazard regression in the follow-up study for T2D incidence (adjusted for sex, age, BMI and HbA1c), kidney disease (adjusted for sex, age, BMI, HbA1c, and eGFR), retinopathy (adjusted for sex, age, BMI and HbA1c), MASL (adjusted for sex, age, BMI, HbA1c, and FLI), progressive MASLD (adjusted for sex, age, BMI, HbA1c, and FIB-4), and DSPN (adjusted for sex, age, BMI, and HbA1c), respectively. The reference group (ref) in the Cox models was defined as a cluster with the lowest event rate that contained at least one event and comprised more than 5% of the total number of samples; *** adj. p ≤0.001, ** adj. p ≤0.01, * adj. p ≤0.05 (Wald test).

We next examined whether the proteomic clusters were associated with divergent cardiovascular diseases in the population-based UK Biobank (Fig. 5). Consistent with recent research linking cardiovascular and renal disease^18^, the HRC cluster showed higher adjusted risks across multiple cardiovascular outcomes, including cardiovascular death, MACE2, three-point MACE (MACE3), stroke, myocardial infarction and hospitalization for heart failure. These associations persisted even after adjustment for age, sex, BMI, HbA1c, lipid-lowering medication use and smoking status (HR range 1.35-1.97; p<0.01). HHC was associated with higher adjusted risks of MACE2, MACE3, myocardial infarction and hospitalization for heart failure, whereas HCC showed higher adjusted risks of cardiovascular death, MACE2, MACE3 and hospitalization for heart failure. Additional associations with selected cardiovascular outcomes were observed in MCC, LCC and MMC (Fig. 5).

**Figure 5.**
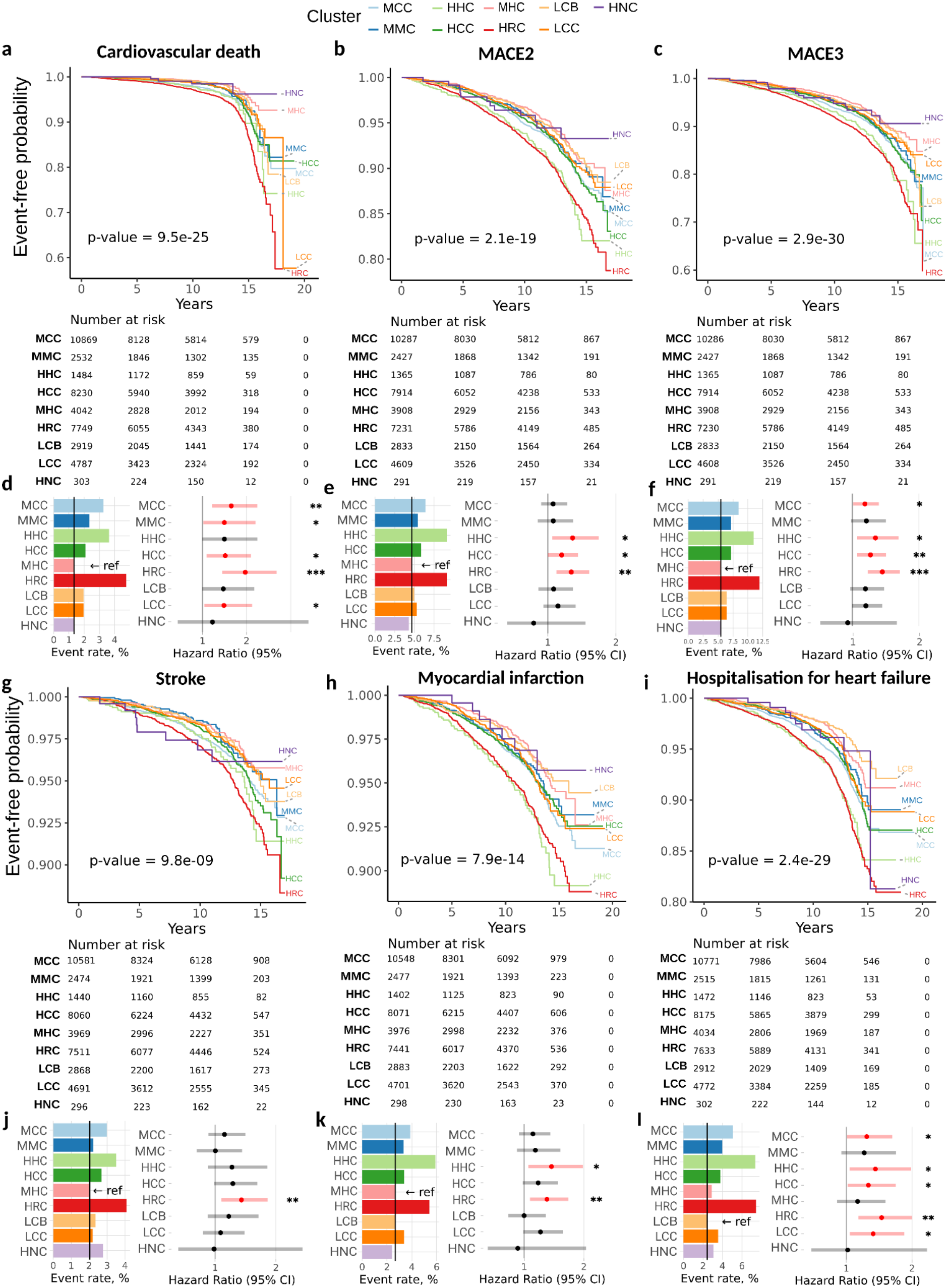
Survival analysis of adverse cardiovascular events by predicted clusters in the UK Biobank. (**a-c, g-i**) Kaplan-Meier plots for cardiovascular death, MACE2, MACE3, stroke, myocardial infarction, and hospitalisation for heart failure, respectively; p-values are from the log-rank test. (**d-f, j-l**) Event rate and Cox proportional hazard regression (adjusted for sex, age, BMI, HbA1c, lipid-lowering medications and smoking status) in the follow-up study for cardiovascular death, MACE2, MACE3, stroke, myocardial infarction, and hospitalisation for heart failure, respectively. The reference group (ref) in cox regression was defined as a cluster with the lowest event rate that contained at least one event and comprised more than 5% of the total number of samples; *** adj. p ≤0.001, ** adj. p ≤0.01, * adj. p ≤0.05 (Wald test).

### Proteomic characterization reveals distinct biology of the clusters

We performed differential abundance analysis on proteome samples from the GDS cohort for each cluster against all remaining individuals (Suppl. Fig. 10, Suppl. Table 4). The number of differentially abundant proteins varied substantially across clusters, with the largest numbers of proteins with higher abundance observed in LCC (356) and HHC (266), and the largest numbers of proteins with lower abundance in MCC (428) and HNC (221). In contrast, HCC showed the fewest decreased proteins (2), whereas MHC had the fewest increased proteins (19; Suppl. Fig. 10a).

The five most statistically significant differentially abundant proteins with increased and decreased abundance for each cluster are shown in Supplementary Fig. 10b and 10c, respectively. The differential protein profiles revealed distinct biological signatures across clusters. HRC was characterized by increased abundance of proteins involved in immune-related processes, including NF-κB signaling, whereas proteins with decreased abundance were enriched for ion channel transport. HHC showed increased abundance of proteins involved in amino acid metabolism, glutathione conjugation, lipid metabolism and elastic fibre formation, whereas proteins with decreased abundance were associated with platelet activation and hemostasis. HCC was characterized by increased abundance of proteins involved in cellular stress responses and detoxification of reactive oxygen species (Suppl. Fig. 11a,b, Suppl. Table 5).

### Proteomic blood profiles are dynamic during disease progression

We next assessed longitudinal changes in proteomic cluster assignments among individuals with T2D in the GDS cohort. For this analysis, samples of blood proteome from people with T2D at the 5-year follow-up were assigned to the proteomic clusters. Cluster assignments showed some redistribution over 5 years (Suppl. Fig. 12a) with MCC, HHC, LCC, and HRC showing the highest retention of the cluster assignment between baseline and follow-up (52, 47, 35, and 32%, respectively), whereas LCB, HNC, and MHC displaying the highest reallocation of the cluster assignments (7, 11, and 14%, respectively; Suppl. Fig. 12b). To investigate potential contributors to this redistribution, we examined three factors: baseline classification certainty, the structure of longitudinal transitions between clusters, and changes in clinical parameters over 5 years.

We first quantified baseline classification certainty using *normalized relative entropy* (NRE), with lower values indicating greater uncertainty in cluster assignment. The median NRE across individuals with T2D was 0.53 (95% CI, 0.50-0.56). HCC showed the highest median NRE of 0.76 (95% CI, 0.72-0.80), whereas MMC showed the lowest (0.34; 95% CI, 0.30-0.41; Suppl. Fig. 12c). In a logistic regression adjusted for baseline cluster, lower baseline NRE was associated with increased odds of reassignment at 5 years. A 0.1-unit decrease in NRE was associated with 16% higher odds of reassignment (OR, 0.84; 95% CI, 0.73-0.95; p=0.007; Suppl. Fig. 12d).

We next assessed whether reassignment followed preferential transition patterns. Shannon entropy was calculated for the distribution of follow-up destinations among individuals whose cluster assignments changed, with baseline clusters treated as starting states and follow-up clusters as destinations. MHC showed lower normalized Shannon entropy (H_norm_=0.75; p=0.004) than expected under the permutation null model (H_null_=0.88; 95% CI, 0.80-0.96; Suppl. Fig. 12e), indicating that reassigned individuals originating from MHC tended to transition into a more restricted set of destination clusters.

To assess whether the clinical change in individuals over 5 years impacted the cluster redistribution, we examined 5-year changes in BMI, ALAT, eGFR, M-value and HbA1c, adjusting for the corresponding baseline parameter and baseline cluster assignment. Greater increases in ALAT were associated with lower odds of reassignment (OR per 1-unit increase in ALAT change, 0.98; 95% CI, 0.97-0.99; p=0.02). Given that HHC showed the highest risk of liver fibrosis, we further examined this cluster separately. Among individuals assigned to HHC at baseline, higher decreases in ALAT in 5 years tended to be associated with greater odds of reassignment at 5 years (OR per 1-unit increase in ALAT change, 0.93; 95% CI 0.83-0.98; p=0.06; Suppl. Fig. 12f). Greater increases in M-value were associated with higher odds of reassignment (OR per 1-unit increase in M-value change, 1.17; 95% CI, 1.01-1.36; p=0.04; Suppl. Fig. 12g).

Finally, in an exploratory analysis, we combined HCC, MCC and LCC into a single CC group because these clusters share the cardiovascular phenotype, and examined longitudinal redistribution between the resulting groups (Suppl. Fig. 12h). Proteomic clusters displayed prominent redistribution towards the merged CC group with the largest proportions of individuals moving from LCB and MHC (56 and 55% for each cluster, respectively). Most individuals assigned to HHC at baseline either remained in HHC (47%) or were reassigned to the CC group (41%). LCB and MHC also showed substantial reassignment between one another, with 22% of individuals initially assigned to LCB moving to MHC and 23% of those initially assigned to MHC moving to LCB.

### Development of parsimonious protein panels for cluster assignment

To develop a simplified protein panel for prediction of the identified proteomic clusters, we performed elastic-net-based feature selection followed by XGBoost classification. In an initial analysis used to determine panel size, classification performance increased with the number of top-ranked proteins and largely plateaued at 10 proteins (macro-averaged one-vs-rest ROC AUC = 0.87; Suppl. Fig. 13a), which was therefore selected as the optimal size for the reduced panel. Next, we sought to select a classifier and to obtain the best 10 proteins predicting 9 targets (9 proteomic clusters) and best 10 proteins predicting 5 targets (4 proteomic clusters with strong risk of complications and “others”). For that we performed repeated nested stratified cross-validation with multinomial logistic regression, *support vector machine* (SVM) and XGBoost classifiers. The logistic regression was shown to have the best overall performance. The resulting two 10-protein classifiers showed high overall discrimination across the nine proteomic clusters (macro-averaged one-vs-rest ROC AUC=0.93) and five targets (macro-averaged ROC AUC=0.93), with cluster-specific AUCs ranging from 0.88-0.97 and 0.83-0.97, respectively (Suppl. Fig. 13b,c). Inspection of logistic regression coefficients revealed cluster-specific contributions among the selected proteins (Suppl. Fig. 13d,e).

## Discussion

To investigate the disease heterogeneity of type 2 diabetes, we applied blood proteomic profiling to identify novel molecular clusters among people with newly diagnosed T2D. We identified distinct molecular groups associated with divergent risks of diabetes-related complications. Importantly, these associations persisted even after adjustment for established clinical covariates, suggesting that the proteomic classification captures biologically relevant heterogeneity beyond conventional clinical measures. Notably, these molecular subgroups were also detectable in individuals with prediabetes in the PLIS cohort and in the general population represented by the UK Biobank, suggesting that molecular heterogeneity precedes the onset of dysglycemia and is associated with divergent trajectories of metabolic disease including its complications. A partial correspondence between proteomic endotypes and the established Ahlqvist phenomic classification, together with broad distribution of these subgroups across proteomic clusters, suggested that the two classifications capture distinct but complementary dimensions of T2D heterogeneity. Notably, SIRD, a high-risk subgroup associated with increased risks of nephropathy and SLD, was enriched in fibrosis-associated and kidney-associated endotypes (HHC and HRC), while showing the lowest representation in LCB and MHC endotypes, which showed the lowest burden of adverse metabolic features. Adding proteomic endotypes to models incorporating conventional clinical covariates and phenomic subgroup assignments improved model fit for four of the six complications examined. Together, these findings suggest that proteomic endotypes capture organ-specific complication biology that is not fully represented by the conventional phenotypes.

Several lines of evidence support the robustness and generalizability of the identified molecular clusters. The proteomic classifier derived in the discovery cohort successfully assigned individuals in independent cohorts spanning different stages of the continuum of metabolic health and disease, resulting in broadly consistent cluster distributions. Furthermore, cluster-specific biological characteristics at baseline, including hepatic and renal phenotypes, were reproduced across cohorts. The replication of associations between proteomic subgroups and prospective clinical trajectories further supports the biological validity of this classification framework.

Several proteomic subgroups exhibited distinct organ-associated phenotypes. HRC represented a renal-associated endotype, characterized by consistently lower eGFR at baseline and the highest risk of incident kidney disease during follow-up across cohorts. HHC emerged as a hepatic endotype, characterized by a highest prevalence of people with MASLD at baseline across discovery and validation cohorts and by the highest risk of hepatic complications during follow-up. MHC emerged as a hepatic-specific cluster with moderate risk of hepatic complications. Interestingly, the two hepatic-associated endotypes HHC and MHC showed distinct profiles of liver disease progression. In UK Biobank, both endotypes were associated with MASLD, whereas only HHC showed a significant association with progressive MASLD. These findings may reflect differences in the underlying hepatic phenotypes, with MHC predominantly capturing steatotic liver disease and HHC representing a phenotype with a more pronounced association with advanced liver disease.

Substantial differences in incident T2D risk were observed among the proteomic clusters identified in individuals without diabetes from PLIS and UK Biobank, with the hepatic endotype HHC exhibiting the highest risk. These findings are consistent with the life-course perspective on T2D prevention, highlighting that biological differences associated with future diabetes risk are already detectable before clinical disease onset^19^. Moreover, the highest risk of T2D in HHC is in line with a previous Mendelian randomization study^20^ linking genetically predicted increases in circulating ALAT and ASAT levels to higher T2D risk, supporting the role of MASLD for the development of T2D. Interestingly, of the 14 proteins previously reported to show increased abundance in individuals with prediabetes who progressed to T2D compared with those who reverted to normoglycaemia within one year^21^, 12 (DCXR, SORD, PTS, KRT18, GSTA3, IL1RA, CPM, CES1, GUSB, ITGA5, PRCP, and ACP5) also showed increased abundance in HHC (see Suppl. Table 4). Moreover, *dicarbonyl/L-xylulose reductase* (DCXR) and *glutathione S-transferase A3* (GSTA3), which were shown in that study to be associated with an increased risk of progression to T2D one year later, ranked among the 25 most differentially abundant proteins characterizing HHC. These findings suggest that HHC captures molecular features previously linked to the transition from prediabetes to T2D, providing further evidence that the identified proteomic endotypes reflect biological processes relevant to early metabolic deterioration.

We showed that the proteomic clusters also capture risks of heterogeneous *cardiovascular* (CV) outcomes. HRC, representing a subgroup with high risk of renal complications, displayed a consistent positive association with all studied cardiovascular outcomes in the UK Biobank, which supports the previous evidence of an interplay among metabolic risk factors, CKD, and the cardiovascular system^22^.

Interestingly, the two hepatic-associated endotypes HHC and MHC displayed distinct CV risk profiles. The hepatic endotype HHC was associated with increased risks of several CV outcomes, supporting the previous findings that liver fibrosis can be a risk factor for CVD^23,24^. In contrast, although MHC was associated with an increased risk of MASL, it was not associated with increased risks of any of the examined CV outcomes and showed the lowest observed CV event rates. This divergence resembles the distinct risk profiles of the cardiometabolic and liver-specific MASLD phenotypes recently described by Raverdy et al.^25^ Despite comparable hepatic disease burden, the cardiometabolic phenotype was associated with increased CV and T2D risks, whereas the liver-specific phenotype showed comparatively limited CV and T2D risks. Together, these findings highlight the heterogeneity of hepatic-associated endotypes and suggest that the presence of hepatic complications does not necessarily translate into increased cardiovascular risk. Moreover, recent evidence linking prediabetes remission to a lower long-term risk of cardiovascular events further supports the concept that metabolic trajectories before the onset of T2D may have important implications for subsequent cardiovascular disease risk^26^.

The cardiovascular-associated clusters HCC, MCC, and LCC showed associations predominantly with CV outcomes without elevated risks of complications associated with other organ systems. All three clusters were associated with increased risks of CV death and hospitalization for heart failure. Additionally, MCC and HCC showed elevated risks of MACE, while HCC was also associated with severe CVD. These findings indicate that several proteomic subgroups exhibited broad susceptibility to CV complications.

The proteomic clusters exhibited distinct molecular features alongside their respective clinical phenotypes. HHC was characterized by increased abundance of proteins associated with hepatic metabolism and oxidative stress. ALDH1A1, one of the top markers in HHC, has previously been detected in the liver during the progression of liver fibrosis as a response to elevated oxidative stress^27,28^. HHC also showed depletion of platelet-associated proteins, including platelet receptors (GP1BA, GP1BB, GP6), granule proteins (PF4, PPBP, CD63), and hepatic-derived hemostatic factors (F2, PLG), suggesting altered platelet-liver axis biology in this endotype. Among the top 12 proteins with increased abundance in HHC there were at least three proteins (PCBD1, RIDA, PTS) with previously not detected direct link to the pathology of SLD. Mutations in PCBD1 and PTS lead to development of tetrahydrobiopterin deficiency (BH4) deficiency^29^, a metabolic disorder that increases the blood levels of phenylalanine.

The proteomic signature of HCC was characterized, among other features, by increased abundance of carbonic anhydrase 2 (CA2), which has previously been reported to be increased in cardiomyocytes from individuals with T2D and to promote cardiomyocyte hypertrophy and cell death *in vitro*^30^. HNC showed reduced abundance of proteins involved in the *MITF-M-regulated melanocyte development* (R-HSA-9730414). Given the reported role of MITF in axonal injury responses and nerve repair^31^, this signature may provide a link between the molecular phenotype of HNC and its association with neuropathy, although the underlying mechanism requires further investigation. Furthermore, *sortilin-related VPS10 domain-containing receptor 2* (SorCS2) demonstrated reduced abundance in HNC (Suppl. Fig. 10c) and contributed specifically to the prediction of this cluster in the reduced classifier (Suppl. Fig. 13c,e). SorCS2 deficiency has been previously associated with reduced neuronal viability^32^, suggesting a possible relationship between SorCS2 dysregulation and the neuropathic phenotype of HNC.

HRC was characterized by an increased abundance of proteins involved in NF-κB signaling, including TNFRSF1A, a receptor known to activate this pathway. This finding is consistent with previous evidence implicating TNFRSF1A-mediated NF-κB activation in acute kidney injury^33^. The negative enrichment of proteins involved in ion channel transport in HRC further supports a potential link between its proteomic signature and renal dysfunction, consistent with evidence for an important role of ion channels in kidney disease^34^. Of note, the reasons why certain proteins, such as the receptor protein TNFRSF1A, are detected in the circulation remain unclear, including the extent to which this is attributable to immune-cell activation, altered shedding or increased release of (small) extracellular-vesicles.

Unlike genetically defined classifications, which are largely static^11^, proteomic clusters are dynamic, reflecting not only genetic predisposition but also environmental and lifestyle influences, metabolic changes, and alterations in organ-specific physiology during disease progression. This is consistent with evidence that the clinical and metabolic characteristics of T2D evolve over time^35^, alongside longitudinal changes in biomarkers such as BMI, fasting insulin, and systolic and diastolic blood pressure following diagnosis^36^. Similarly, a long-term longitudinal analysis of clinically defined diabetes subgroups reported changes in individual subgroup assignments ranging from 14% to 81% over 4–6 years, despite broader differences in subgroup-associated risk-factor profiles remaining recognizable throughout follow-up^37^. In line with these observations, our longitudinal analysis revealed redistribution across proteomic clusters over five years, without compromising the overall reproducibility of the clustering. Changes in M-value and ALAT were associated with greater redistribution, whereas long-term cluster membership was most stable in the HHC cluster.

Lower baseline classification certainty was associated with greater likelihood of subsequent cluster reassignment. This suggests that people with less distinct baseline proteomic profiles are more likely to cross cluster boundaries over time, potentially reflecting overlapping molecular features or intermediate phenotypes. However, classification uncertainty alone cannot distinguish genuine biological overlap from other sources of variation in the longitudinal cluster assignment.

Finally, exploratory analysis of the combined cardiovascular-associated CC group revealed substantial redistribution toward this group, particularly among individuals initially assigned to LCB and MHC, which exhibited relatively favorable clinical profiles at baseline. This pattern raises the possibility that CV risk-associated molecular features emerge over time in individuals initially characterized by more favorable profiles. Aging and the accumulation of cardiometabolic risk factors could contribute to this pattern, although these explanations remain speculative. Further analyses linking individual transitions to longitudinal CV risk factors and clinical outcomes will be needed to establish the biological significance of this pattern.

The cluster assignment is based on protein markers not routinely measured in clinical practice which prevents immediate clinical applicability of the proposed classification. Translation into clinical practice will require development and validation of a simplified biomarker panel. Therefore, we propose a 10-protein panel that demonstrates good overall discrimination across the nine proteomic clusters with good discrimination across clusters (AUC, 0.84-0.97). This proof-of-concept study confirms the feasibility of identifying molecular subgroups using a restricted panel of proteins. Further, prospective validation in independent cohorts will be required before implementation in clinical practice. In addition, some complication estimates in the GDS and PLIS cohorts were limited by the number of events. The associations were therefore further evaluated in the substantially larger UK Biobank cohort, providing independent evidence for the clinical relevance of the identified subgroups. Furthermore, the three independent cohorts used in the study are of predominantly White/European ancestry, which can limit the transferability of findings to non-European populations. Thus, the study requires validation in the non-European cohorts.

Our findings suggest that the molecular heterogeneity associated with T2D extends beyond diabetes itself. Proteomic signatures identified in individuals with recent-onset T2D were also detectable in prediabetes and the general population, where they were associated with distinct trajectories of metabolic and organ-specific disease. These observations suggest that differences in biological susceptibility to liver, kidney and cardiovascular disease may already exist before diabetes develops, rather than only arising as a consequence of hyperglycemia. Importantly, the proteomic profiles provided prognostic information beyond conventional clinical characteristics and established diabetes subtypes for selected complications, highlighting their potential relevance for earlier risk assessment. Together, these findings offer a broader perspective on the heterogeneity of T2D and its complications, suggesting that the markedly different clinical trajectories observed among individuals with diabetes may, at least in part, reflect pre-existing differences in organ-specific vulnerability.

## Methods

### Study populations

This study investigated 3 independent cohorts. The key anthropometric and metabolic parameters of the participants are displayed in Supplementary Table 5.

### GDS

The German Diabetes Study (GDS; ClinicalTrials.gov Identifier number: NCT01055093) is a prospective longitudinal cohort study with individuals newly diagnosed with diabetes mellitus – less than 12 months after diagnosis - and also includes a control group^38^. The participants are aged between 18 and 69 years at baseline. Comprehensive follow-up evaluations are conducted at 5-year intervals for at least 20 years, while annual telephone interviews are conducted to assess, among other things, the development of diabetes-related complications used in this study.

### PLIS

The Prediabetes Lifestyle Intervention Study (PLIS; ClinicalTrials.gov Identifier number: NCT01947595) is a prospective multicenter randomized controlled clinical trial with individuals with prediabetes. Participants aged 18 to 75 years have a confirmed diagnosis of prediabetes, defined as having impaired fasting glucose, impaired glucose tolerance, or both, according to the American Diabetes Association (ADA) criteria. Follow-up assessments continued for up to 9 years to track the long-term progression of T2D.

### UK Biobank

UK Biobank is a large prospective study with over 500,000 participants aged between 40 and 69 years at recruitment. The design and conduct of the study have previously been described in detail^39^. In UK Biobank, people with T2D were identified using an established algorithm^40^ with modifications^41^.

### Sample acquisition and processing

The GDS and PLIS biobank serum samples (stored at −80 °C) were thawed on ice and aliquoted into 96-well plates according to a randomization scheme. The aliquots were then stored at −80 °C on dry ice until shipment. Proteins in serum were measured by proximity extension assay technology using the OlinkExplore 3072 panel from Olink Proteomics (Uppsala, Sweden). Protein concentrations are provided in NPX units, where an increase of one unit represents a doubling of the concentration. This allows for within-assay comparison of samples.

### Ascertainment of clinical outcomes

In the GDS cohort, CKD was identified using eGFR (≤60 mL/min/1.73m^2^, 2021 CKD-EPI creatinine-cystatin C equation); risk of advanced liver fibrosis was determined by FIB-4 score (>2.67); diagnosis of retinopathy was based on Fundus photography in both eyes. Two-point MACE (MACE2) was based on self-reported diagnoses of heart attack or stroke. DSPN staging was defined according to the Toronto Consensus criteria^42^. CAN was defined according to standardized cardiovascular autonomic function testing as previously described^43^. Definite CAN was defined as three or more abnormal indices. Individuals from the GDS cohort were assigned to Ahlqvist subgroups using the nearest centroid approach with the centroids published by Ahlqvist et al^10,17,44^.

In the PLIS cohort, CKD was identified using eGFR (≤60 mL/min/1.73m^2^, 2021 CKD-EPI creatinine equation); risk of MASL was determined by the fatty liver index (FLI; ≥60); diagnosis of diabetes was based on ADA criteria.

In the UK Biobank, eGFR was calculated using the 2021 CKD-EPI Creatinine-Cystatin Equation. Kidney disease was ascertained using ICD-10 codes E11.2 (non-insulin-dependent diabetes mellitus with renal complications), N18 (chronic renal failure), self-reported illness code 1607 (diabetic nephropathy), or uACR (>30 mg/g). MASL was ascertained using ICD-10 code K76.0 (fatty (change of) liver, not elsewhere classified). Progressive MASLD was determined by ICD-10 code K74 (hepatic fibrosis), self-reported illness code 1158 (liver failure/cirrhosis), or FIB-4 score (>2.67). Incident diagnosis of type 2 diabetes was identified using the date of first appearance of non-insulin-dependent diabetes mellitus (data-field 130708). Retinopathy was identified using ICD-10 codes: E11.3 (T2D with ophthalmic complications), E14.3 (unspecified diabetes with ophthalmic complications), H36.0 (diabetic retinopathy), as well as self-reported illness code 1276 (diabetic eye disease). Neuropathy was ascertained using ICD-10 codes: G63.2 (diabetic polyneuropathy), G62.9 (polyneuropathy, unspecified), G62.8 (other specified polyneuropathies), E11.4 (T2D with neurological complications), E14.4 (unspecified diabetes with neurological complications), M14.2 (diabetic arthropathy), as well as self-reported illness codes: 1468 (diabetic neuropathy) and 1255 (peripheral neuropathy). Incident stroke and myocardial infarction were defined using the ICD-10 codes specified in the UK Biobank algorithmically defined outcomes for stroke and myocardial infarction, respectively. Cardiovascular death was ascertained using national registry data and ICD-10 codes I00–I99 (diseases of the circulatory system) and G45.9 (transient cerebral ischemic attack, unspecified). MACE2 was defined as the occurrence of stroke or myocardial infarction. Three-point MACE (MACE3) was defined as the occurrence of any of the following outcomes: stroke, myocardial infarction, or CV death. Hospitalization for heart failure was ascertained using ICD-10 codes: I50 (heart failure), I11.0 (hypertensive heart disease with (congestive) heart failure), I13.0 (hypertensive heart and renal disease with (congestive) heart failure), and I13.2 (hypertensive heart and renal disease with both (congestive) heart failure and renal failure).

SCORE2 and SCORE2-Diabetes were calculated as recommended^45^.

### Pre-processing and normalization of the proteome

The initial proteome datasets comprised 2,944 proteins measured in 1,691 and 858 participants from the GDS and PLIS cohorts, respectively. Among the GDS participants, 933 were diagnosed with T2D, 449 with type 1 diabetes (T1D), 17 with *latent autoimmune diabetes in adults* (LADA), 4 with *maturity onset diabetes of the young* (MODY), 8 with inconclusive diagnosis, and 280 included as control. To harmonize NPX values between the GDS and PLIS cohorts, 22 shared overlapping samples (bridge samples) measured in both Olink projects were used for bridge normalization. GDS was used as the reference dataset, and assay-specific adjustment factors were calculated from the median paired differences in NPX values between the bridge samples. The resulting adjustment factors were applied to the PLIS dataset to align its NPX values with the GDS reference.

Proteins flagged as “EXCLUDED” by Olink quality control were removed, resulting in 2,904 proteins. Six *proteins–interleukin-6* (IL6), *tumor necrosis factor* (TNF), indoleamine *2,3-dioxygenase 1* (IDO1), *interleukin-8* (CXCL8), *leiomodin-1* (LMOD1), *protein scribble homolog* (SCRIB)–were measured multiple times across panels in the Olink Explore 3072 assay and showed high inter-panel correlation between measurements (mean pairwise Pearson’s r=0.94), except for the TNF assay of the Neurology sub-panel, which was discarded from analysis. Therefore, one measurement per protein was retained (OID20473, TNF; OID20563, IL6; and OID20631, CXCL8 from the Inflammation panel and OID30563, IDO1; OID30547, LMOD1; and OID30558, SCRIB from the Inflammation II panel), resulting in 2,886 distinct proteins.

The GDS proteome dataset was preprocessed in additional steps. 66 samples were flagged as hemolytic by visual assessment of the aliquot tube and excluded from the analysis. Quality control (QC) of the GDS cohort identified a batch of 51 samples with a marked reduction in the abundance of coagulation-related proteins, including BDNF, PF4, VWF, ANGPTL1, PDGFB and PPBP, consistent with a plasma-like sample profile. These samples also were excluded. PaCMAP analysis further revealed 24 outliers originating from the same collection site, which were subsequently excluded. To account for sex-associated variation in protein abundance, protein abundances were z-score standardized separately within females and males and the resulting proteome matrixes were subsequently combined. One of the samples for which sex information was missing was excluded from the analysis. Samples from 431 individuals with T1D, 16 with LADA, 3 with MODY, and 7 with inconclusive diagnosis were excluded from the analysis. Samples collected in 2005-2006 formed a distinct group in the PaCMAP representation. All of these samples were from individuals with T2D. To mitigate the batch effect associated with samples collected in 2005-2006, protein abundances in these samples were linearly rescaled for each protein to match the mean and standard deviation estimated from T2D samples collected after 2006. The resulting proteome matrix was subsequently robustly scaled using iterative Huber scaling to reduce the influence of outliers (Supplement S1). To avoid including individuals initially diagnosed with T2D but exhibiting features consistent with T1D or LADA, we excluded 20 participants classified as *severe autoimmune diabetes* (SAID)^10^. The final dataset contained 809 individuals with T2D and 263 individuals without diabetes (included in the GDS study as controls).

Likewise, the PLIS plasma proteomic matrix underwent sex-specific z-score standardization followed by iterative Huber scaling. Samples from people with normal glucose tolerance or diabetes mellitus at baseline were excluded from the analysis.

In the UK Biobank, OlinkExplore proteomic measurements were available for 54,967 participants with plasma samples. Participants with fewer than 1,500 valid protein measurements were excluded from the analysis. Only the 2,886 proteins retained in the GDS discovery analysis were included in the UK Biobank analysis. The resulting proteomic matrix contained approximately 2.1% missing values, which were imputed using k-nearest-neighbor imputation (k = 10). Next, protein abundances were z-score standardized separately within females and males to account for sex-associated variation. To mitigate potential batch effects associated with the UK Biobank assessment centre, each protein was regressed on the assessment centre, and the assessment-centre effect was removed for proteins showing an association at p≤0.01. Finally, the resulting proteome matrix was robustly scaled using iterative Huber scaling.

Flow chart for the identification of the participants included in the study is presented on Suppl. Fig. 14.

### Feature selection for the *de novo* clustering

To identify proteins with highest impact on the proteome variation, factor analysis using R package MOFA2 version 1.18.0 was performed^46^. The training option “drop_factor_threshold” was set to 0.02 to drop factors explaining less than 2% of variance. The factor analysis revealed 5 factors. Proteins with highest weights for each factor (the 5th and 95th quantiles) were chosen as proteins mostly driving the variance of the data. Finally, highly correlating features among chosen features were thinned out by choosing only one protein among proteins with correlation coefficient (Pearson correlation calculated on factor weights) ≥0.95, which has the highest absolute weight in the factor analysis. The final set of proteins contained 309 proteins, which were used for the network-based *de novo* clustering.

### Network-based *de novo* clustering

To identify clusters of individuals based on their serum proteomic profiles, a network-based clustering approach was applied similar to that implemented in the Seurat R package^47^. Starting from the harmonized serum proteome matrix with 309 proteins after feature selection, we performed *principal component analysis* (PCA) and retained the first 50 principal components. A *k-nearest neighbor* (KNN) graph was then constructed in which each sample was connected to its ten nearest neighbors, with distances calculated using the Euclidean metric in the 50-dimensional PCA space. The Louvain algorithm^48^ was subsequently applied to partition the samples into clusters. Clusters containing fewer than 50 samples were merged with the nearest cluster in the KNN graph. If a small cluster was not connected to any samples outside the cluster, it was merged with the largest cluster.

The resolution parameter of the Louvain algorithm determines the overall granularity of the clustering. To identify an optimal value, we scanned a wide range of resolution parameters and evaluated the reproducibility of the resulting clustering patterns (Suppl, Fig. 2). For each resolution value, the clustering procedure was repeated 100 times and the average pairwise *adjusted Rand index* (ARI) was calculated across runs. The ARI quantifies the similarity between two cluster assignments, with higher values indicating greater agreement. A resolution of 1.1 yielded the highest mean ARI and was therefore selected as the optimal resolution. At this resolution, the clustering procedure initially yielded 10 clusters. We subsequently assessed the stability of the reference clustering obtained at the selected resolution. The clustering procedure was repeated 1,000 times using the same algorithm and parameters but different random seeds. To quantify cluster stability, we evaluated the frequency of cluster merging and splitting across iterations and the movement of individual samples between clusters. For each cluster obtained in an iteration, the corresponding reference cluster was determined by enumerating the number of shared samples. Supplementary Fig. 3 illustrates the probability of two reference clusters merging into a single cluster, whereas Supplementary Fig. 15 shows the proportion of shared samples across reference clusters. Clusters with a merging probability >0.5 were considered unstable and merged, resulting in a final partition of nine clusters.

### Classifier for de novo cluster prediction

We trained a multiclass XGBoost classifier to predict membership in the nine *de novo* T2D clusters. Proteomic samples from individuals with T2D were partitioned into training, validation, and held-out test sets using a 60%/20%/20% split while preserving the relative frequencies of all clusters. Hyperparameters were optimized with Optuna^49^ by maximizing the macro-averaged one-vs-rest ROC AUC on the validation set. To account for differences in cluster size, class-weighted training was applied. The optimized model was retrained on the combined training and validation sets and evaluated on the independent test set. One-vs-rest ROC curves were generated for each cluster to assess discriminative performance. The final classifier showed strong separation among clusters and achieved a weighted ROC AUC of 0.96 on the held-out test set (Suppl. Fig. 16), supporting its use for assigning cluster membership probabilities and predicted labels to new samples.

### Detection of cluster-specific proteins and pathways

The differential abundance analysis was performed using R package limma^50^ version 3.64.3 which uses linear models with an empirical Bayes framework. The differentially abundant proteins were defined as proteins with an adjusted p-value of ≤0.05 and absolute log2 fold change threshold of ≥0.584 (≥1.5-fold change). *Gene set enrichment analysis* (GSEA) was performed with the R package clusterProfiler version 4.16.0^51^. As a signed statistic for GSEA, t-statistic from limma output was used in the analysis. The reported pathways are with adjusted p-value [permutation test] ≤0.05 unless stated otherwise.

### Elastic-net-based feature selection for reduced proteomic classifier

Feature selection was performed exclusively within the development set using repeated nested stratified cross-validation, without access to the held-out test set. The outer resampling procedure comprised five stratified folds repeated five times, yielding 25 outer resampling iterations. Within each outer-training fold, 50 Optuna^49^ trials with five-fold stratified inner cross-validation were used to tune an elastic-net multinomial logistic regression model. Each pipeline included median imputation and standardization fitted only on the corresponding training fold, followed by SAGA logistic regression. The regularization strength C was sampled logarithmically between 10^-4^ and 10^2^, and the elastic-net mixing parameter was selected from predefined values between 0.05 and 1.00. Hyperparameters were selected using a one-standard-error rule: among models whose mean inner-CV balanced accuracy was within one standard error of the best-performing model, the model selecting the fewest markers was chosen. The selected model was then refitted on the complete outer-training fold. A marker was considered selected when the Euclidean norm of its class-specific standardized coefficients exceeded 10^-6^. Markers were ranked primarily by selection frequency across outer fits, followed by the median and mean coefficient norm among fits in which they were selected. This approach prioritized markers that were reproducibly selected across resampled datasets rather than those identified by a single fitted model.

For each predefined panel size (N = 1, 2, 3, 5, 7, 10, 15, 20, 25, 30, 40 or 50), the top N markers from the elastic-net stability ranking were used to train a multiclass XGBoost classifier. To enable direct comparison across panel sizes, XGBoost hyperparameters were optimized once using the 50-marker panel and 200 Optuna trials with the *tree-structured Parzen estimator* (TPE) sampler on a stratified 75%/25% split of the development set. The search covered tree depth, minimum child weight, gamma, learning rate, row and column subsampling, and L1 and L2 regularization. Models were trained for up to 10,000 boosting iterations with 50-round early stopping based on multiclass log loss, while Optuna trials were optimized according to macro-averaged *one-versus-rest* (OvR) ROC AUC. The resulting hyperparameters and optimal number of boosting iterations were subsequently held fixed across all panel sizes. For final model fitting at each panel size, median imputation was fitted on the complete development set, and the XGBoost model was trained using class-balanced sample weights. Performance was evaluated on the untouched held-out test set.

### Analysis of subtype redistribution from baseline to 5-year follow-up

To harmonize NPX values between the baseline measurements and 5-year follow-up from the GDS cohort, the datasets were bridge normalised with baseline datasets used as a reference. Only measurements flagged “PASS” by Olink quality control were retained in the analysis. The adjustment for sex was done as described above. Three samples with more than 20% of missing values were removed from the dataset. The proteomic matrix contained approximately 0.173% missing values, which were imputed using k-nearest-neighbor imputation (k = 10). The batch-effect driven by the Olink project was eliminated using the ComBat function from the R package sva (version 3.56.058). The resulting proteome matrix was robustly scaled using iterative Huber scaling. Only samples from individuals with T2D were retained in the analysis. The samples were classified to the proteomic clusters using XGBoost classifier. Finally, only samples, for which baseline cluster assignments were available, were retained in the analysis. The final dataset contained 319 samples. The Sankey plots were built using the R package ggsankey (version 0.0.9).

*Normalized relative entropy* (NRE) was used as a metric of classification uncertainty ranging from 0 to 1 with a lower NRE value indicating greater uncertainty in an individual’s cluster assignment. The calculation of NRE classification to determine uncertainty in type 2 diabetes subtypes was used before^52^. The NRE was calculated as follows:

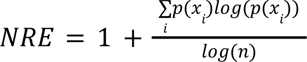, where n is the number of groups. The classification probabilities needed for the NRE calculation were extracted from the XGBoost classifier.

To detect structural longitudinal transitions, normalised Shannon entropy was calculated as follows:

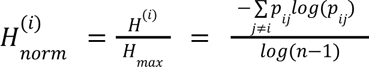, where n is the number of clusters.

To assess whether longitudinal cluster transitions were more concentrated than expected under random reassignment, we performed a constrained permutation analysis among individuals whose cluster assignments changed between baseline and the 5-year follow-up. Follow-up cluster labels were randomized using a swap-based procedure, with each proposed swap accepted only if both individuals remained assigned to clusters different from their respective baseline clusters. This preserved the observed frequencies of follow-up destinations and the number of reassigned individuals originating from each baseline cluster while excluding transitions in which the baseline and follow-up assignments were identical. Normalized Shannon entropy of destination clusters was calculated for each randomized assignment. One-sided Monte Carlo p-values were calculated as the proportion of permutations showing entropy values less than or equal to the observed value, using an adjusted formula with +1 in the numerator and denominator.

To estimate the association between different variables and 5-year cluster reassignment, logistic regression was performed using generalized linear models utilized by glm function from the stats R package (version 4.5.1).

### Developing a 10-marker multiclass plasma biomarker panel

We developed two 10-marker plasma biomarker panels for classification of nine targets (9 clusters) and five targets (4 clusters with strong risks of complications and others) using repeated nested stratified *cross-validation* (XV). The outer XV consisted of five stratified folds and was repeated 10 times using repeat-specific shuffled partitions. Within each repeat, the same outer folds were used for all candidate classifiers, providing paired performance estimates across algorithms. For each outer-training partition, hyperparameters were optimized by four-fold stratified inner XV using the same inner partitions across candidate algorithms. Multinomial *logistic regression* (LR), *radial-basis-function support vector classification* (RBF-SVM), and XGBoost were optimized using 40, 60, and 100 Optuna TPE trials, respectively. The optimization objective was macro-averaged OvR ROC-AUC. Weighted and unweighted fitting strategies were evaluated within the inner XV; for multiclass XGBoost, class balancing was implemented using individual-level sample weights rather than scale_pos_weight.

All data-dependent preprocessing and feature selection were performed using only the corresponding training partition. Marker abundances were median-imputed where necessary and standardized using parameters estimated from training samples only. Feature selection was performed using an elastic-net multinomial logistic-regression model. Markers were ranked according to the L2 norm of their class-specific regression coefficients, with the regularization strength and elastic-net mixing parameter optimized within the inner XV. Exactly the 10 highest-ranked markers were subsequently supplied to each candidate classifier. For XGBoost, the number of boosting iterations was determined by early stopping using a stratified subset of the corresponding training data rather than being treated as a major hyperparameter-search dimension. No synthetic oversampling was used.

After inner-loop optimization, the selected preprocessing, feature-selection, and classifier configuration was refitted using the complete outer-training partition and used to generate class probabilities for the untouched outer-test partition. Thus, within each repeat, concatenation of the five outer-test partitions provided one out-of-fold prediction for every individual and classifier. Across the 10 repeats, each person consequently contributed 10 independently resampled out-of-fold predictions per classifier.

Classifier performance was primarily compared using pooled macro-averaged OvR ROC-AUC from the repeated outer-test predictions. Additional measures included outer-fold ROC-AUC, macro- and weighted F1 scores, balanced accuracy, overall accuracy, log loss, subtype-specific sensitivity and specificity, and confusion matrices. Classifiers whose macro-AUCs differed by less than the larger of 0.01 AUC or the applicable outer-fold standard error were regarded as practically tied, in which case the simpler classifier was preferred. Subtype-specific ROC curves were constructed from the repeated out-of-fold predictions, and confidence intervals were estimated by stratified bootstrap resampling at the individual level so that repeated predictions from the same person remained grouped during resampling.

Following selection of the classifier family (LR) and weighting strategy from the nested-CV analysis, a final non-nested four-fold Optuna optimization was performed using the complete development cohort to estimate the hyperparameters to be used in the locked logistic-regression model. The selected weighting strategy was fixed according to the nested-CV result. The complete preprocessing procedure, feature selector, resulting 10-marker panel, and classifier were then fitted using all development individuals to obtain the final model for application to new samples. Because this model was fitted using the complete development cohort, its apparent performance on these individuals was not considered an estimate of generalization performance; predictive performance was instead reported from the repeated nested-CV outer predictions.

### Statistical analysis

To reveal the pairwise differences for anthropometric, demographic, clinical and metabolic parameters between the individual with and without T2D in the GDS cohort, statistical analysis using Wilcoxon rank sum test was performed.

Baseline event analyses were performed using Fisher’s exact test for categorical variables. Cox proportional hazard regression models were fitted to study the associations of *de novo* clusters with risks of different events in the follow-up period. When standard Cox regression demonstrated monotone likelihood in case of sparse events, Firth’s penalized Cox regression was applied. Cox regression was performed with and without adjustment for clinical parameters. In UK Biobank, baseline was defined as the time period between 90 days before and after the first visit in an UK Biobank assessment center. For some CVD events (severe CVD, myocardial infarction, stroke, MACE) in UK Biobank, survival curves were truncated at 17 years due to limited numbers at risk at later time points. In PLIS, survival curves were truncated at 10 years due to limited numbers at risk at later time points.

To calculate Harrell’s C-index and statistically compare two C-indices, R package compareC (version 1.3.3) was used^53^.

For visualization, the dimensionality of the proteome matrix was reduced to two dimensions using Pairwise Controlled Manifold Approximation (PaCMAP)^54^.

## Data Availability

Proteomics data from the GDS and PLIS are available upon application to the German Center for Diabetes Research (DZD) through its Use & Access process (; https://www.dzd-ev.de/en/research/research-data/access-to-data-and-biosamples). The GDS phenomic dataset analysed in this study is not available publicly because it is subject to national data protection laws and restrictions imposed by the ethics committee to ensure privacy of study participants. However, they can be applied for through an individual project agreement with Prof. Dr. Michael Roden, Principal Investigator of the GDS. The study protocol and the individual methods have been published (Szendroedi et al., 2016) and are unrestrictedly available. Processing scripts used in the presented analysis can be found at GitHub (https://github.com/codialab/t2d-proteome).

## Data availability

Proteomics data from the GDS and PLIS are available upon application to the German Center for Diabetes Research (DZD) through its Use & Access process (;https://www.dzd-ev.de/en/research/research-data/access-to-data-and-biosamples). The GDS phenomic dataset analysed in this study is not available publicly because it is subject to national data protection laws and restrictions imposed by the ethics committee to ensure privacy of study participants. However, they can be applied for through an individual project agreement with Prof. Dr. Michael Roden, Principal Investigator of the GDS. The study protocol and the individual methods have been published (Szendroedi et al., 2016) and are unrestrictedly available. Processing scripts used in the presented analysis can be found at GitHub (https://github.com/codialab/t2d-proteome).

## Acknowledgements

We thank all study sites of the German Center for Diabetes Research (DZD) for their contributions to the German Diabetes Study (GDS) and/or the Prediabetes Lifestyle Intervention Study (PLIS). We are also grateful to all study participants and to the staff at the participating sites, in particular the Clinical Research Center at the Institute for Clinical Diabetology, German Diabetes Center, for their excellent work, commitment, and support. This research has been conducted using the UK Biobank Resource under Application Number 319680.

## Unnamed Authors

GDS Study Group, Version 1.0.0, 2026. DOI: 10.5281/zenodo.25375671 PLIS Study Group, Version 1.0.0, 2026. DOI: 10.5281/zenodo.25377821

## Author contributions

MR and AB conceived the study. PL performed the proteomic, bioinformatic, and statistical analyses, drafted the manuscript and generated figures for the manuscript. TP developed and implemented the clustering and classification approaches and contributed to drafting the manuscript and generating figures. DD supervised and contributed to the bioinformatic analysis. YC assisted with analysis of PLIS data. RW, DD, CH, RJvS., LS, AB, and MR supervised the study. DZD partners conducted the GDS and PLIS study and collected the clinical data. ST coordinated sample storage and aliquot preparation, AP and SH conducted the OLINK experiments. OPZ, KB contributed to the collection and processing of clinical data. SS provided expert advice on the epidemiological aspects of the study. OK advised on certain aspects of the statistical analysis. KJD provided nephrological, GB neurological, and RG ophthalmological data from GDS. All authors reviewed and approved the final manuscript.

