## Supplement S1 for "Organ-specific vulnerability precedes the clinical onset of type 2 diabetes"

### Supplementary information

#### Supplement S1

---

**Iterative Huber Scaling**

---

**Input** Data matrix $X \in \mathbb{R}^{m \times n}$, Huber threshold $\delta$, maximum number of iterations $T$, and convergence tolerance $\varepsilon$.

**Output** Robustly normalized matrix $X$.

---

**For** $t = 1, \ldots, T$:

1. Store previous matrix. $X_{prev} \leftarrow X$.

2. **Column normalization**. For each column $j$, estimate its Huber location $\mu_j$ and scale $\sigma_j$ then update each entry:

   $$X_{ij} \leftarrow (X_{ij} - \mu_j) / \sigma_j$$

3. **Row normalization.** For each row $i$, estimate its Huber location $\mu_i$ and scale $\sigma_i$, then update each entry:

   $$X_{ij} \leftarrow (X_{ij} - \mu_i) / \sigma_i$$

4. **Convergence check.** Calculate the median absolute change:

   $$d□ = \text{median}_{i,j} \, |X_{ij} - (X_{prev})_{ij}|$$

   Terminate if $d_t < \varepsilon$; otherwise continue to the next iteration

**Return** $X$

---

##### Robust center and scales estimate

The center estimate $\mu$ is initialized using the sample median and the scale estimate $\sigma$ using the median absolute deviation. Standardized residuals $r_i = (x_i - \mu)/\sigma$ and Huber weights $w_i = min(1, \delta / |r_i|)$ are iteratively computed, with $w_i = 1$ when $r_i = 0$.

The center estimate is updated by the weighted mean and the scale by the weighted root-mean-square deviation from the updated center estimate. This is repeated until the estimates converge or the maximum number of inner iterations is reached. We further applied a small positive lower bound to the scale to avoid division by zero.

**Note**. Column normalization precedes row normalization in each iteration because the initial OLINK (NPX) measurements may have incomparable scales across assays.

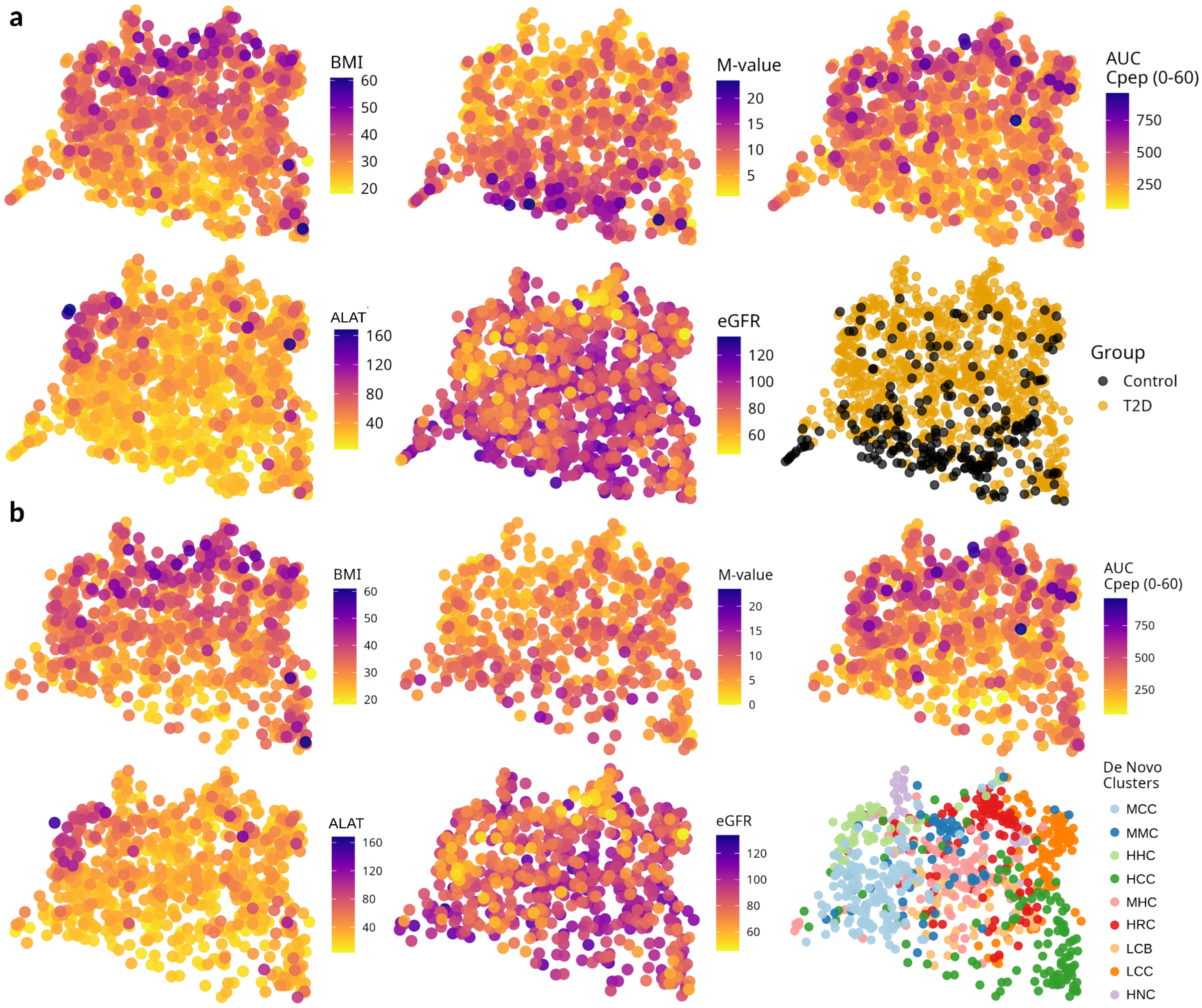


**Suppl. Figure 1. Distribution of clinical parameters and identified *de novo* clusters** (**a**) in individuals with and without T2D, (**b**) in T2D individuals from the GDS cohort only. AUC Cpep (0-60) – area under the curve for C-peptide (ng/mL) released in the first 60 min; ALAT – alanin-aminotransferase (U/L); eGFR – estimated glomerular filtration rate (ml/min/1.73$m^2$). Dimensionality of datasets was reduced to a 2-D representation using PaCMAP.

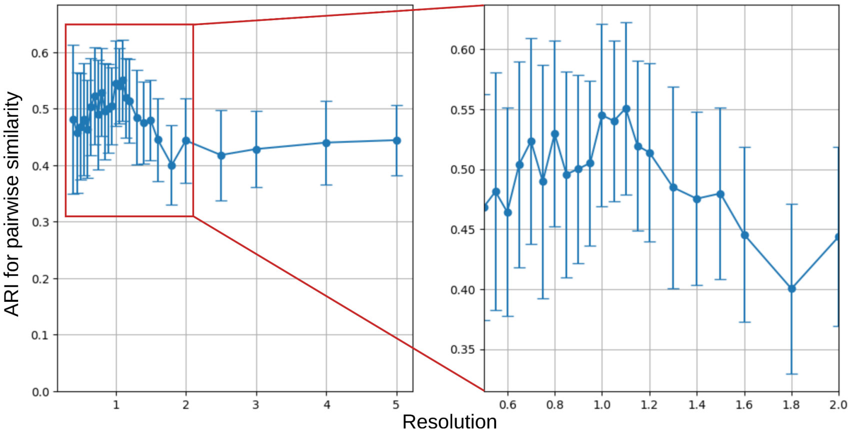


**Suppl. Figure 2. Selection of the optimal Louvain resolution parameter** based on clustering reproducibility, measured by the mean adjusted Rand index (ARI) across repeated clustering runs.

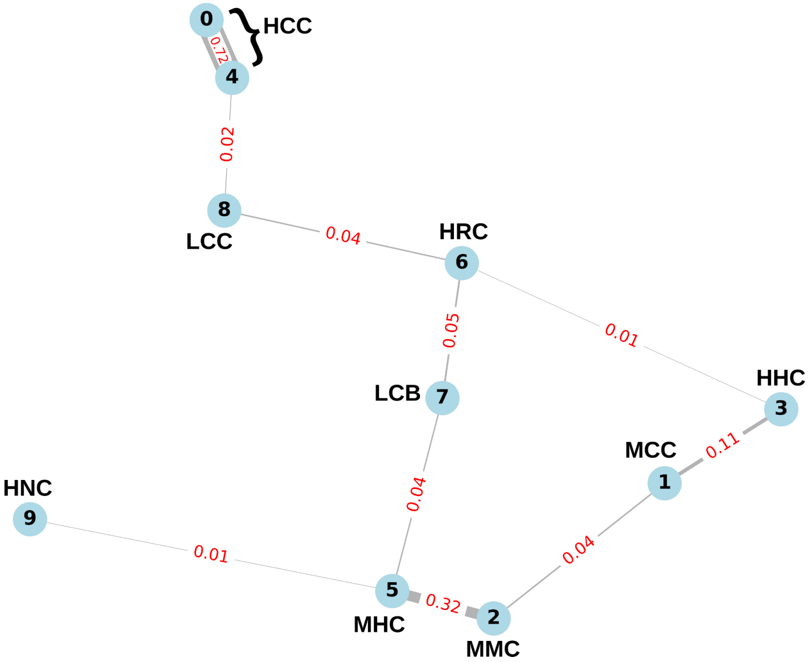


**Suppl. Figure 3. Cluster merging probabilities under subsampling.** Network representation of the tendency of clusters to merge during repeated subsampling and reclustering. Louvain clustering was repeated 10 times using independent 70% subsamples of the 809 samples, with 309 input features, 50 principal components, and a resolution parameter of 1.1. Nodes represent clusters in the reference clustering. For each subsampled clustering, reference and resampled clusters were linked by their best overlap matches; two reference clusters were considered merged when both mapped to the same cluster in a subsampled solution. Edge weights indicate the fraction of the 10 subsampling runs in which each pair of reference clusters merged, with thicker edges indicating higher merging probability. Numerical edge labels show the corresponding probabilities; edges with probabilities ≤0.01 are omitted.

**Suppl. Table 1.** Prevalence of diabetes-related complications among *de novo* clusters at baseline in the GDS cohort.

| Event | MCC | MMC | HHC | HCC | MHC | HRC | LCB | LCC | SNC | p-value |
|---|---|---|---|---|---|---|---|---|---|---|
| DSPN, (%) | 15.3 | 9.1 | 12.2 | 14.9 | 14.5 | 16.1 | 9.4 | 11.8 | **17.4** | 0.939 |
| CAN, (%) | 11.6 | 9.4 | 12.2 | 20.3 | 4.5 | 14.3 | 10 | 10.1 | **20.8** | 0.165 |
| CKD, (%) | 4.3 | 1.5 | 8.8 | 2 | 0 | **9.9** | 1.7 | 1.1 | 0 | **0.003** |
| Risk of advanced liver fibrosis, (%) | 1.2 | 0 | **12.0** | 4.2 | 0 | 1.3 | 0 | 0 | 0 | **<0.001** |
| Retinopathy, (%) | **4.0** | 0 | 2.0 | 3.9 | 1.5 | 2.7 | 0 | 0 | 0 | 0.443 |

*Baseline characteristics were compared using Fisher’s exact test for categorical variables.*

**Suppl. Table 2. Association of *de novo* clusters with risk of complications during the follow-up period** in the GDS cohort by Cox proportional hazard regression. The reference group is individuals without T2D from the GDS cohort.

| Outcome | Cluster | Unadjusted HR (95% CI) | p-value | Adjusted HR (95% CI) | p-value | Events/N of samples |
|---|---|---|---|---|---|---|
| MACE2 | MCC | 7.08 (1.54, 32.60) | **0.012** | 4.46 (0.90, 22.17) | 0.067 | 10/82 |
| | MMC | 3.70 (0.67, 20.45) | 0.133 | 2.50 (0.43, 14.66) | 0.309 | 4/58 |
| | HHC | 4.54 (0.75, 27.39) | 0.098 | 2.92 (0.44, 19.57) | 0.269 | 3/47 |
| | HCC | 9.26 (2.01, 42.67) | **0.004** | 6.90 (1.41, 33.68) | **0.017** | 10/68 |
| | MHC | 5.56 (1.16, 26.63) | **0.031** | 3.55 (0.70, 17.95) | 0.126 | 8/77 |
| | HRC | 2.58 (0.43, 15.56) | 0.301 | 1.54 (0.23, 10.08) | 0.654 | 3/76 |
| | LCB | 0.70 (0.03, 16.93) | 0.996 | 0.61 (0.03, 14.85) | 0.738 | 0/37 |
| | LCC | 3.75 (0.75, 18.81) | 0.107 | 2.78 (0.53, 14.50) | 0.225 | 6/91 |
| | SNC | 5.43 (1.07, 27.49) | **0.041** | 3.91 (0.73, 20.96) | 0.111 | 6/49 |
| CKD | MCC | 3.57 (1.23, 10.38) | **0.019** | 2.19 (0.72, 6.69) | 0.167 | 11/112 |
| | MMC | 2.16 (0.61, 7.62) | 0.231 | 1.30 (0.35, 4.82) | 0.697 | 5/62 |
| | HHC | 4.89 (1.48, 16.16) | **0.009** | 2.66 (0.74, 9.52) | 0.132 | 6/54 |
| | HCC | 1.91 (0.55, 6.66) | 0.311 | 1.18 (0.33, 4.26) | 0.798 | 5/95 |
| | MHC | 1.46 (0.38, 5.57) | 0.582 | 0.89 (0.22, 3.55) | 0.872 | 4/74 |
| | HRC | 7.56 (2.75, 20.79) | **<0.001** | 3.67 (1.24, 10.86) | **0.019** | 16/94 |
| | LCB | 0.70 (0.08, 6.03) | 0.312 | 0.48 (0.05, 4.28) | 0.513 | 1/57 |
| | LCC | 0.66 (0.13, 3.43) | 0.619 | 0.54 (0.10, 2.89) | 0.471 | 2/92 |
| | SNC | 1.02 (0.19, 5.42) | 0.980 | 0.82 (0.15, 4.50) | 0.822 | 2/38 |
| FIB-4-defined fibrosis risk | MCC | 10.89 (0.37, ∞)* | **0.046** | 6.59 (0.56, ∞)* | 0.148 | 3/80 |
| | MMC | 10.15 (0.32, ∞)* | 0.075 | 7.45 (0.55, ∞)* | 0.139 | 2/57 |
| | HHC | 36.69 (1.35, ∞)* | **<0.001** | 28.62 (2.63, ∞)* | **0.003** | 5/48 |
| | HCC | 1.84 (0.02, ∞)* | 0.762 | 1.19 (0.01, ∞)* | 0.931 | 0/68 |
| | MHC | 17.17 (0.62, ∞)* | **0.008** | 10.44 (1.05, ∞)* | **0.044** | 5/77 |
| | HRC | 5.91 (0.15, ∞)* | 0.234 | 2.70 (0.13, ∞)* | 0.534 | 1/76 |
| | LCB | 11.93 (0.31, ∞)* | 0.096 | 8.75 (0.43, ∞)* | 0.156 | 1/36 |
| | LCC | 3.91 (0.10, ∞)* | 0.367 | 3.58 (0.18, ∞)* | 0.408 | 1/91 |
| | SNC | 1.85 (0.02, ∞)* | 0.762 | 1.56 (0.01, ∞)* | 0.828 | 0/48 |
| DSPN | MCC | 6.28 (0.70, 56.56) | 0.101 | 4.05 (0.42, 39.50) | 0.228 | 4/77 |
| | MMC | 9.69 (1.08, 86.95) | **0.043** | 7.03 (0.74, 67.09) | 0.090 | 4/52 |
| | HHC | 1.14 (0.03, 37.89) | 0.936 | 1.09 (0.03, 36.60) | 0.958 | 0/37 |
| | HCC | 1.88 (0.12, 30.24) | 0.656 | 1.35 (0.08, 22.76) | 0.834 | 1/62 |
| | MHC | 1.89 (0.12, 30.44) | 0.652 | 1.22 (0.07, 20.68) | 0.890 | 1/62 |
| | HRC | 10.35 (1.21, 88.80) | **0.033** | 5.90 (0.62, 56.37) | 0.123 | 5/68 |
| | LCB | 4.61 (0.29, 73.91) | 0.280 | 3.42 (0.20, 57.38) | 0.392 | 1/29 |
| | LCC | 1.58 (0.10, 25.33) | 0.747 | 1.08 (0.06, 17.98) | 0.956 | 1/80 |
| | SNC | 21.76 (2.69, 175.99) | **0.004** | 17.03 (1.97, 147.59) | **0.010** | 8/40 |

| | | | | | | |
|---|---|---|---|---|---|---|
| CAN | MCC | 4.33 (0.10, ∞)* | 0.329 | 2.78 (0.13, ∞)* | 0.524 | 1/77 |
| | MMC | 14.15 (0.44, ∞)* | **0.024** | 9.46 (0.77, ∞)* | 0.084 | 3/52 |
| | HHC | 3.07 (0.03, ∞)* | 0.585 | 2.05 (0.01, ∞)* | 0.736 | 0/37 |
| | HCC | 5.42 (0.13, ∞)* | 0.258 | 4.21 (0.20, ∞)* | 0.358 | 1/62 |
| | MHC | 5.10 (0.12, ∞)* | 0.276 | 3.45 (0.16, ∞)* | 0.43 | 1/62 |
| | HRC | 5.53 (0.13, ∞)* | 0.252 | 3.94 (0.18, ∞)* | 0.394 | 1/68 |
| | LCB | 13.51 (0.32, ∞)* | 0.080 | 9.09 (0.45, ∞)* | 0.146 | 1/29 |
| | LCC | 4.21 (0.10, ∞)* | 0.339 | 2.98 (0.14, ∞)* | 0.488 | 1/80 |
| | SNC | 26.84 (0.89, ∞)* | **0.001** | 18.30 (1.71, ∞)* | **0.013** | 5/40 |
| Retinopathy | MCC | 8.36 (1.04, 66.89) | **0.045** | 8.87 (0.97, 80.73) | 0.052 | 10/69 |
| | MMC | 6.34 (0.73, 54.92) | 0.093 | 7.47 (0.79, 70.81) | 0.079 | 5/42 |
| | HHC | 5.98 (0.61, 58.38) | 0.123 | 8.28 (0.75, 91.68) | 0.084 | 3/29 |
| | HCC | 6.99 (0.84, 57.84) | 0.071 | 8.44 (0.95, 74.86) | 0.055 | 7/63 |
| | MHC | 5.44 (0.63, 47.21) | 0.124 | 5.26 (0.57, 49.00) | 0.144 | 5/53 |
| | HRC | 8.75 (1.04, 73.40) | **0.045** | 12.11 (1.29, 113.90) | **0.029** | 6/51 |
| | LCB | 5.87 (0.53, 65.25) | 0.150 | 7.85 (0.64, 95.63) | 0.106 | 2/25 |
| | LCC | 4.78 (0.58, 39.53) | 0.147 | 4.54 (0.52, 39.82) | 0.172 | 7/60 |
| | SNC | 2.24 (0.20, 25.38) | 0.515 | 2.22 (0.19, 26.43) | 0.527 | 2/29 |

*HR – Hazard Ratio, Adjusted HR – all Cox proportional hazard regression models were adjusted for age, sex, BMI, HbA1c; the model with MACE2 were additionally adjusted for lipid lowering medications; CKD – chronic kidney disease; MACE2 – two-point major adverse cardiovascular events; DSPN – distal sensorimotor polyneuropathy, CAN – cardiac autonomic neuropathy.*

** the upper confidence bound was not estimable due to sparse events*

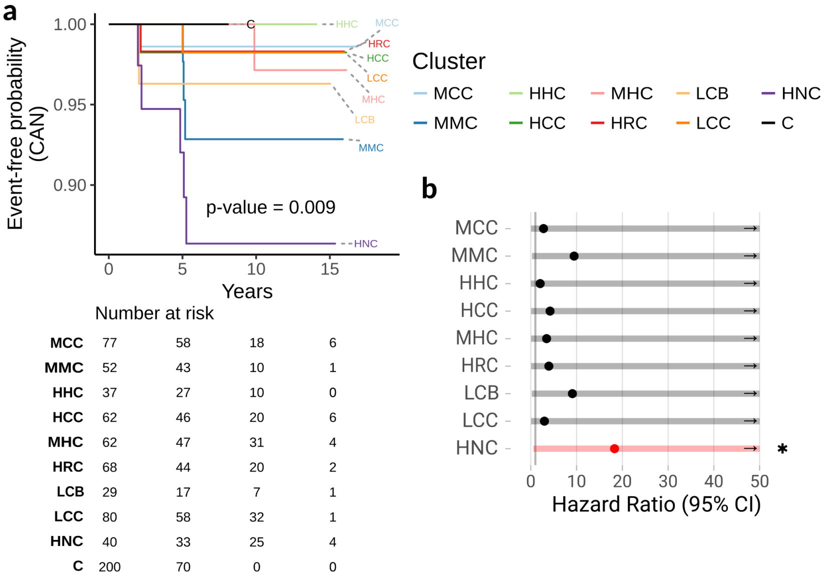


**Suppl. Figure 4. Survival analysis of cardiac autonomic neuropathy (CAN) by de novo clusters in the GDS cohort.** (**a**) Kaplan-Meier plot. P-value is from the log-rank test.; (**b**) Cox proportional hazard regression (adjusted for sex, age, BMI and HbA1c). The reference group in the Cox regression is participants without T2D. C – group of participants without T2D; * adj. $p \leq 0.05$ (Wald test).

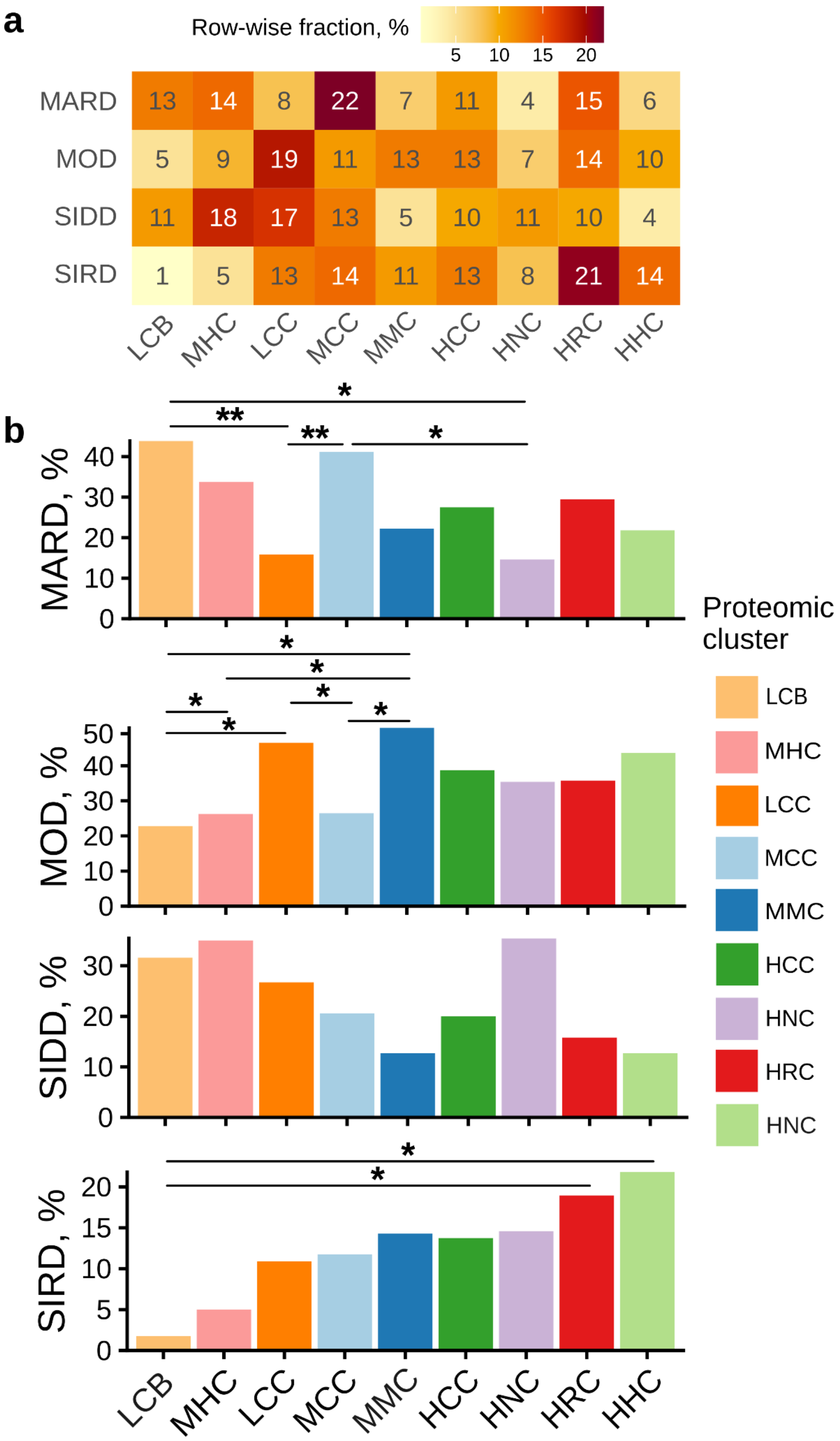



**Suppl. Figure 5. Relationship between phenomic subgroups and proteomic clusters.** (**a**) Distribution of each Ahlqvist subgroup across proteomic clusters, expressed as the percentage of participants within each Ahlqvist subgroup assigned to each proteomic cluster; (**b**) Composition of each proteomic cluster according to Ahlqvist subgroup, expressed as the percentage of participants within each proteomic cluster belonging to each Ahlqvist subgroup; Asterisks indicate enrichment based on pairwise Fisher’s exact tests (** adj. $p \leq 0.01$, * adj. $p \leq 0.05$).

**Suppl. Table 3. Predictive performance of clinical subtypes and proteomic clusters.** *Attached*

**Suppl. Table 4. Differential abundance analysis of proteins among the proteomic clusters in the GDS cohort.** *Attached*

**Suppl. Table 5. Gene set enrichment analysis of proteins among the proteomic clusters in the GDS cohort.** *Attached*

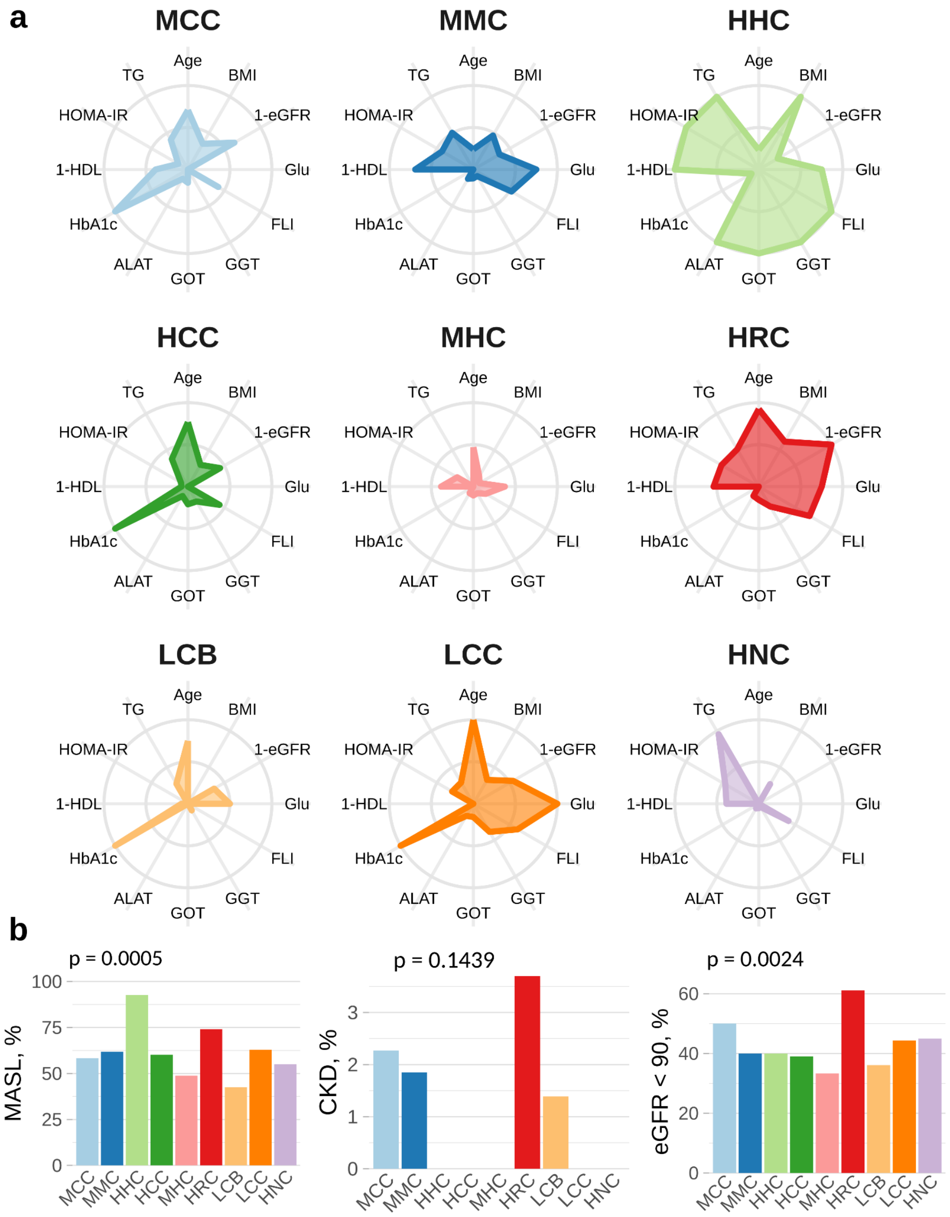


**Suppl. Figure 6. Cluster-specific characteristics of individuals with prediabetes from the PLIS cohort.** (**a**) Radar plots with mix-max scaling of the median values of the variables. The eGFR and HDL values were inverted so that all variables displayed have the same direction, i.e. higher values indicating more unfavourable risk factor levels. (**b**) Distribution of complications among *de novo* clusters at baseline; p-values are from Fisher’s exact test for categorical variables; ASAT – aspartate-aminotransferase; GGT – Gamma-glutamyltransferase; FLI – fatty liver index; ALAT – alanin-aminotransferase; Glu – fasting glucose; eGFR – estimated glomerular filtration rate; TG – triglycerides; HDL – high-density lipoprotein.

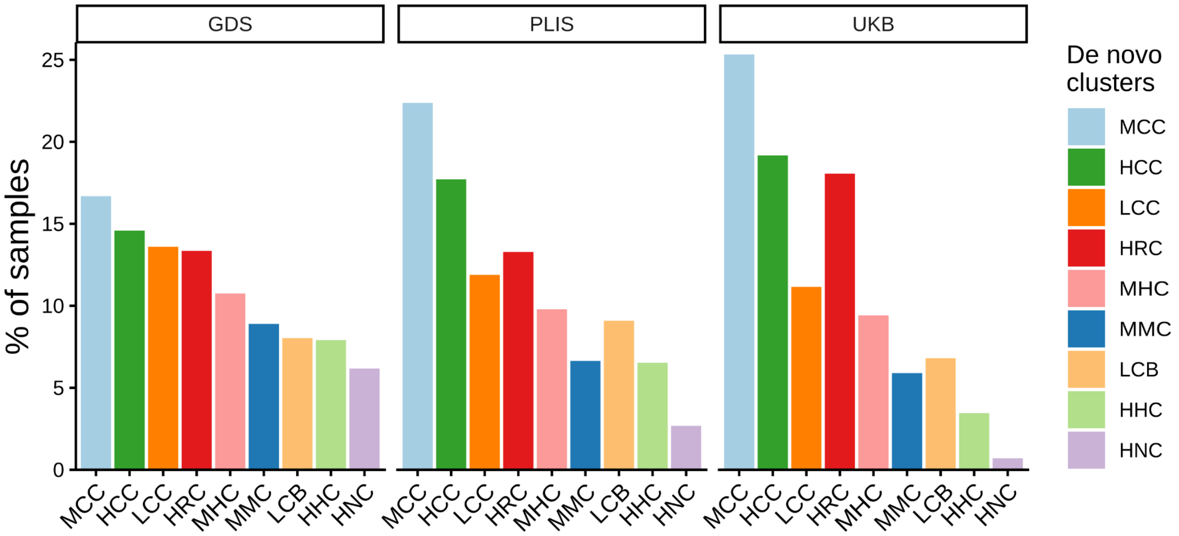


**Suppl. Figure 7. Distribution of individuals among the clusters in the three studied cohorts.** The clusters are presented in descending order of the number of participants in the GDS cohort.

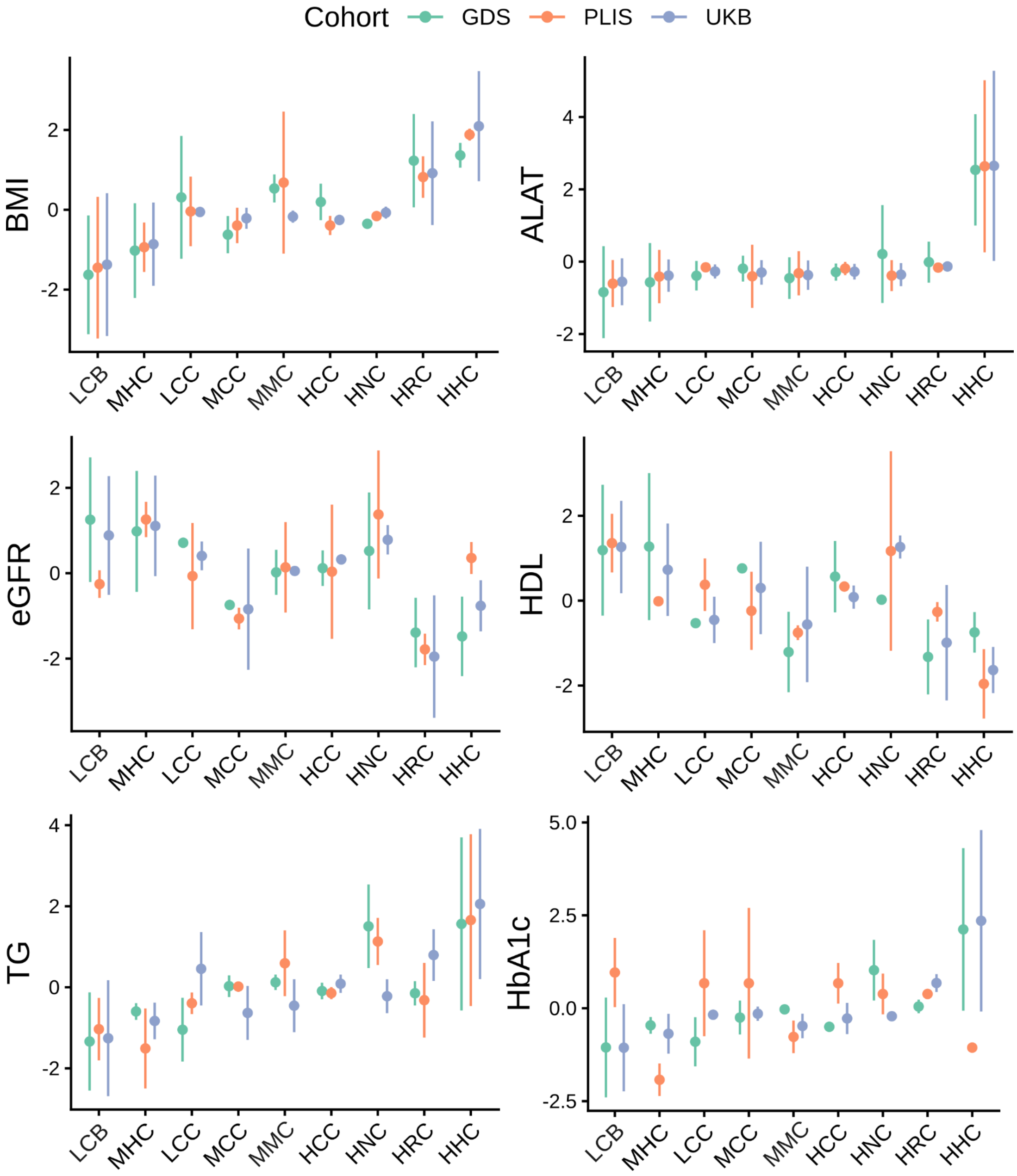


**Suppl. Figure 8. Distribution of the clinical parameters among the clusters in the GDS, PLIS, and UK Biobank.** ALAT – alanin-aminotransferase; eGFR – estimated glomerular filtration rate; TG – triglycerides; HDL – high-density lipoprotein. Clinical parameters were z-standardized separately within each cohort to account for cohort-specific differences in mean and variance. Points represent cluster means and error bars indicate s.d.; values therefore reflect deviations from the cohort-specific mean in units of the cohort-specific s.d.

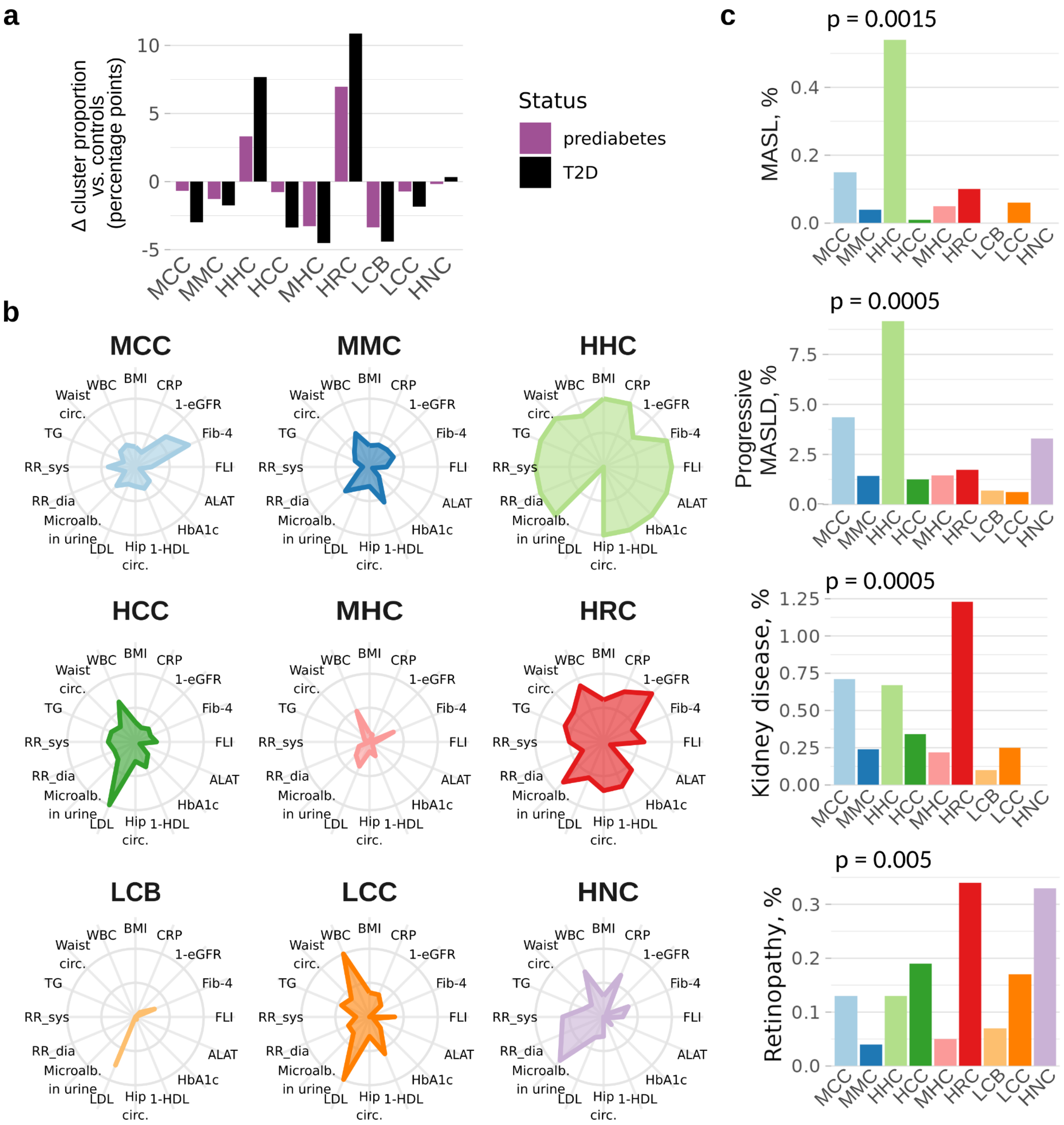


**Suppl. Figure 9. Cluster-specific characteristics of individuals from the UK Biobank.** (**a**) Change in cluster proportions in prediabetes and T2D relative to people without prediabetes/T2D (Controls); for each status group, the proportion of individuals assigned to each de novo cluster was calculated as the number of individuals in the cluster divided by the total number of individuals within that status group. Bars show the difference in cluster proportion between individuals with prediabetes or T2D and controls, expressed in percentage points. (**b**) Radar plots with mix-max scaling of the median values of the variables. The eGFR and HDL values were inverted so that all variables displayed have the same direction, i.e. higher values indicating more unfavourable risk factor levels. (**c**) Distribution of complications among *de novo* clusters at baseline; p-values are from Fisher’s exact test for categorical variables; FLI – fatty liver index; ALAT – alanin-aminotransferase; HDL – high-density lipoprotein; eGFR – estimated glomerular filtration rate; RR_sys – systolic blood pressure; RR_dia – diastolic blood pressure; WBC – white blood cells.

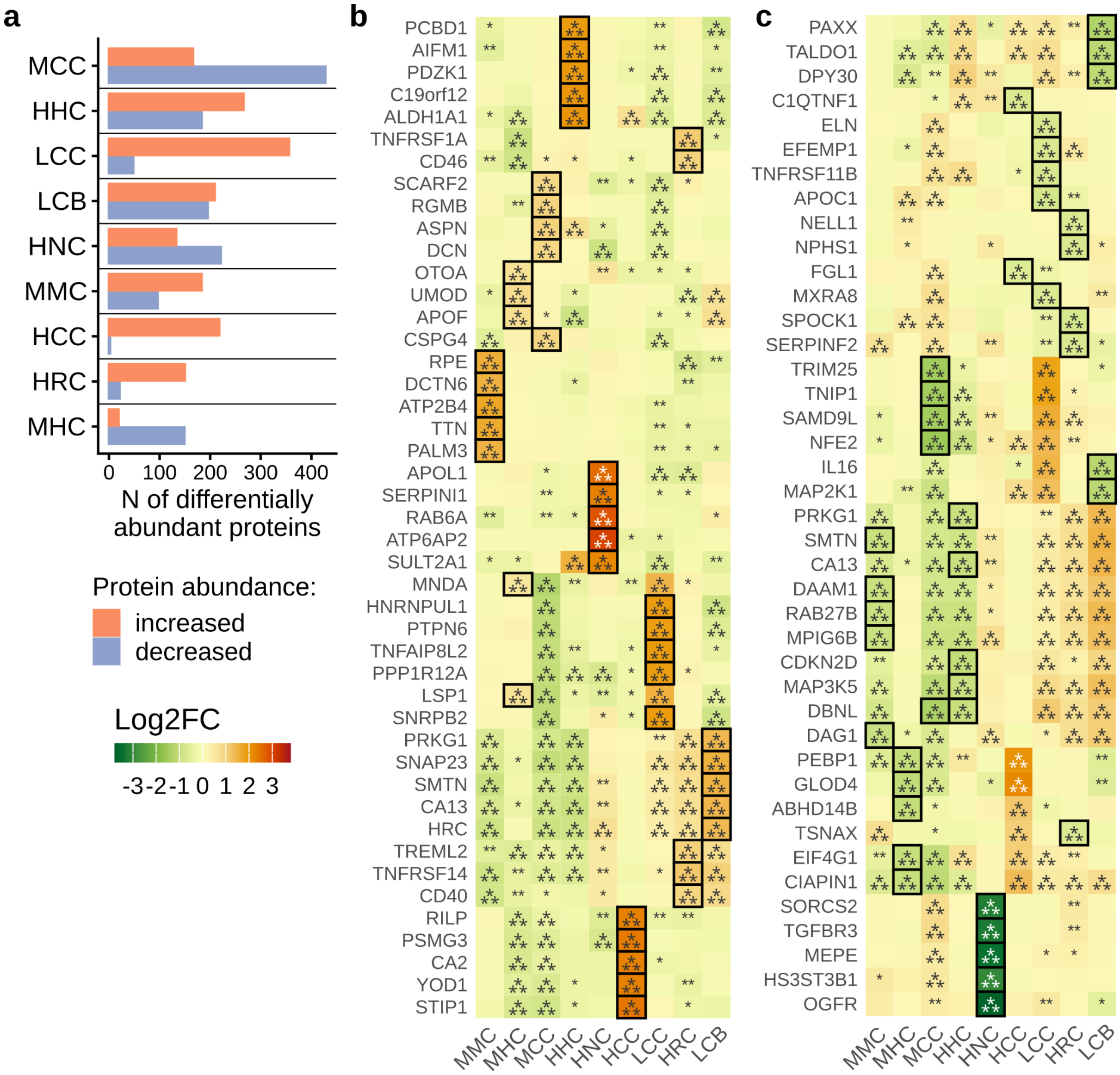


**Suppl. Figure 10. Proteomic signatures of the de novo identified type 2 diabetes clusters.** (**a**) Summary of the differentially abundant proteins in the clusters (one vs. others). (**b**) Most significantly differentially abundant proteins with increased abundance in a cluster vs. the rest of the clusters. (**c**) Most significantly differentially abundant proteins with decreased abundance in a cluster vs. the rest of the clusters. Log2FC – log2 fold change; ⁂ - adj. p <= 0.001, ** - adj. p <= 0.01, * - adj. p <= 0.05. Framed rectangles depict the top proteins for the corresponding cluster.

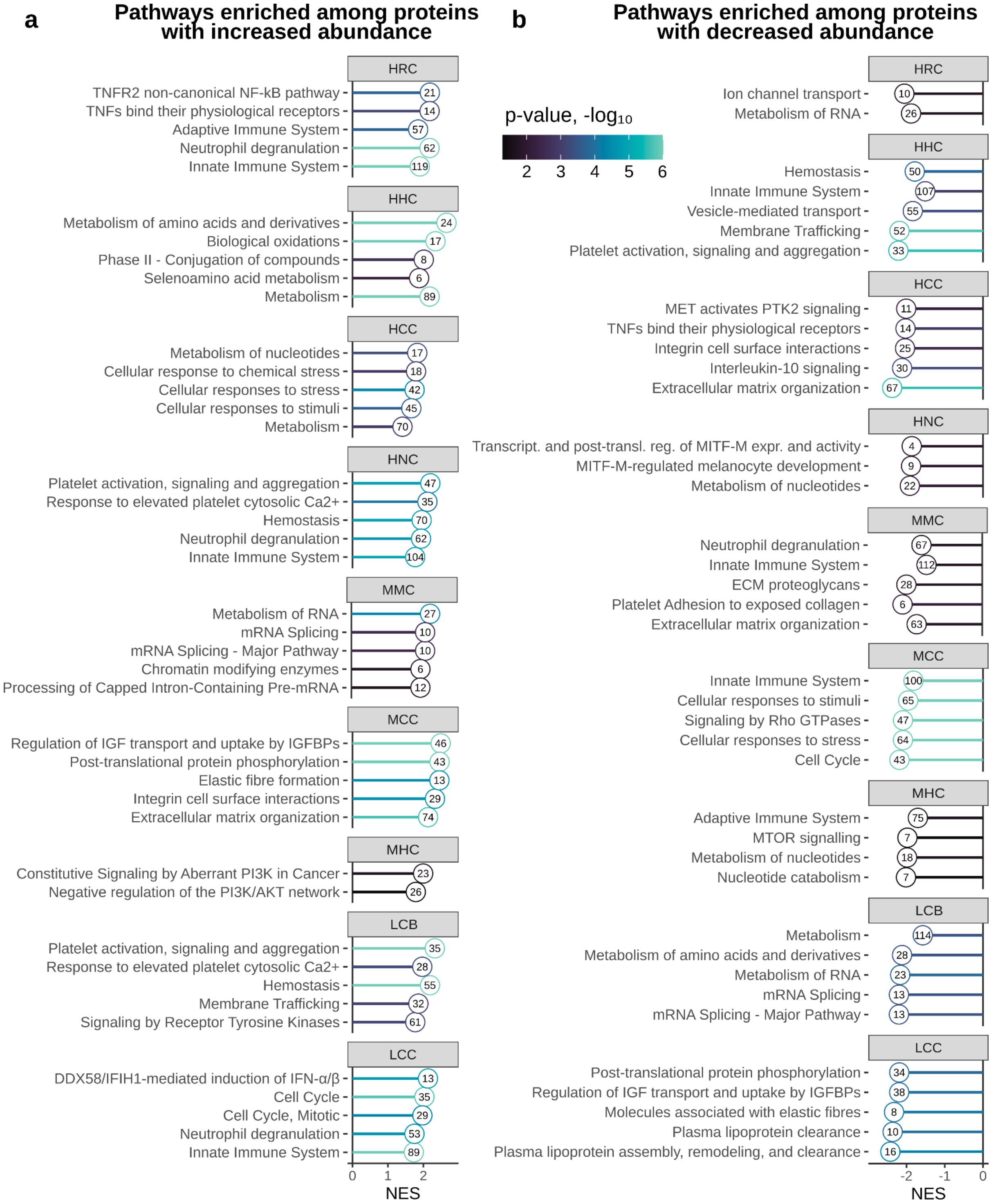


**Suppl. Figure 11. Pathways enriched in the *de novo* clusters**: (**a**) among proteins with increased abundance; (**b**) among proteins with decreased abundance. Number in the circles reflects number of proteins that contributes most to the enrichment result and color indicates pathway significance ($-log_{10}$ p-value). NES – normalized enrichment score.

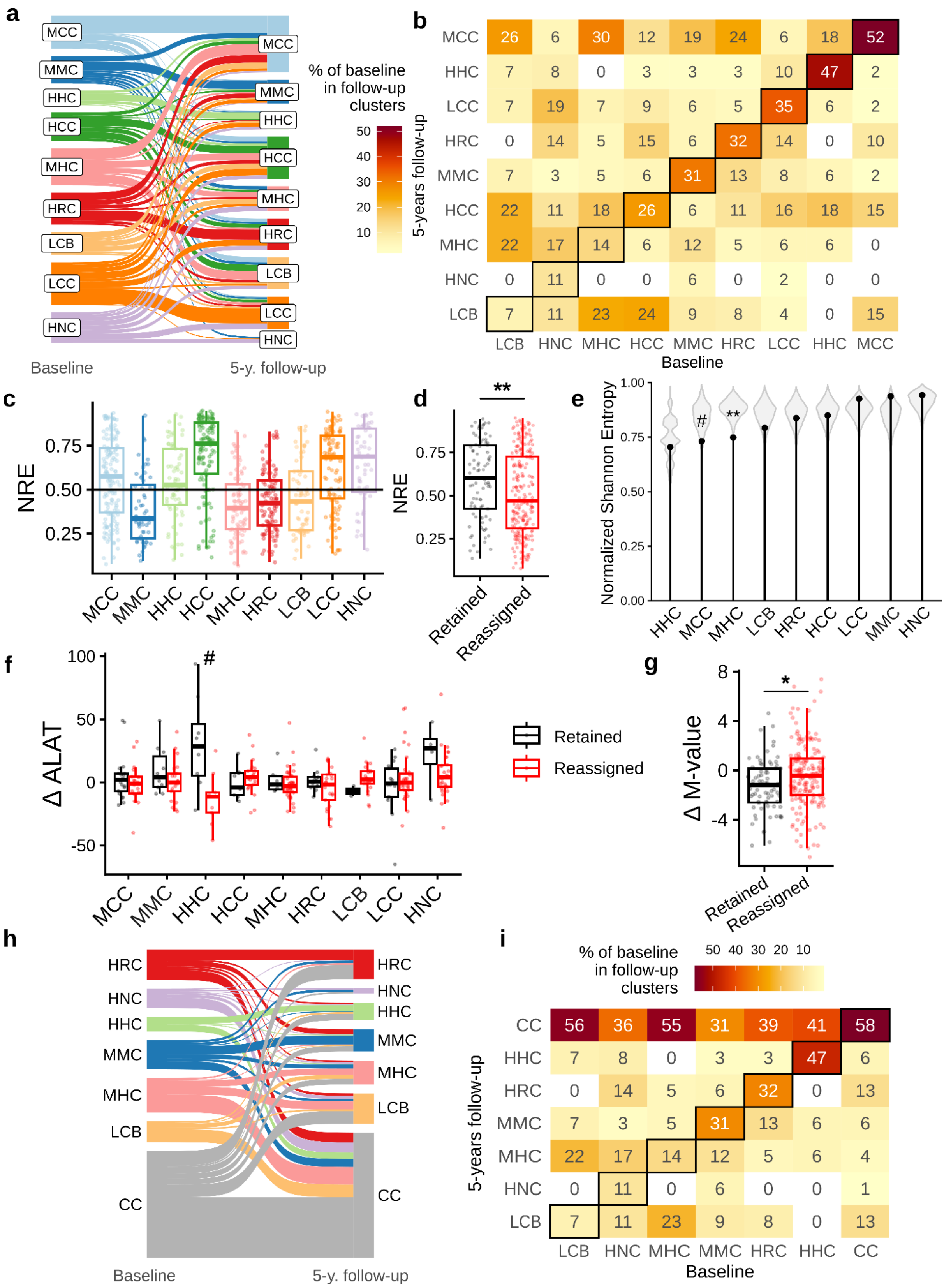


**Supplementary Figure 12. Subtype redistribution of T2D individuals in the GDS cohort from baseline to 5-year follow-up.** (**a**) Sankey plot of migration pattern from baseline to 5 year follow-up; (**b**) Matrix plot of distribution of people among clusters from baseline compared to 5-year follow-up; columns and raws are ordered by values on the diagonal; (**c**) Distribution of normalised relative entropy (NRE) among the proteomic clusters; (**d**) NRE in individuals retained and reassigned their cluster assignment in 5-year follow-up compared to baseline. p-value is from logistic regression; (**e**) Normalized Shanon entropy among the proteomic clusters. Dots depict the observed values of Normalized Shanon entropy. Violin plots in grey depict distribution of normalized Shanon entropy from the randomized sample permutations. P-values are empirical from a permutation test; (**f**) Distribution of 5-year change in ALAT among the clusters. The cluster assignment is from the baseline classification; (**g**) Distribution of 5-year change in M-value in the people retained and reassigned their cluster assignment in 5-year follow-up compared to baseline; (**h**) Sankey plot of migration pattern from baseline to 5 year follow-up with merged HCC, MCC and LCC in the CC group; (**i**) Matrix plot of distribution of people among clusters from baseline compared to 5-year follow-up with merged HCC, MCC and LCC in the CC group; columns and raws are ordered by values on the diagonal; ** $p \leq 0.01$, * $p \leq 0.05$, # $p \leq 0.01$.

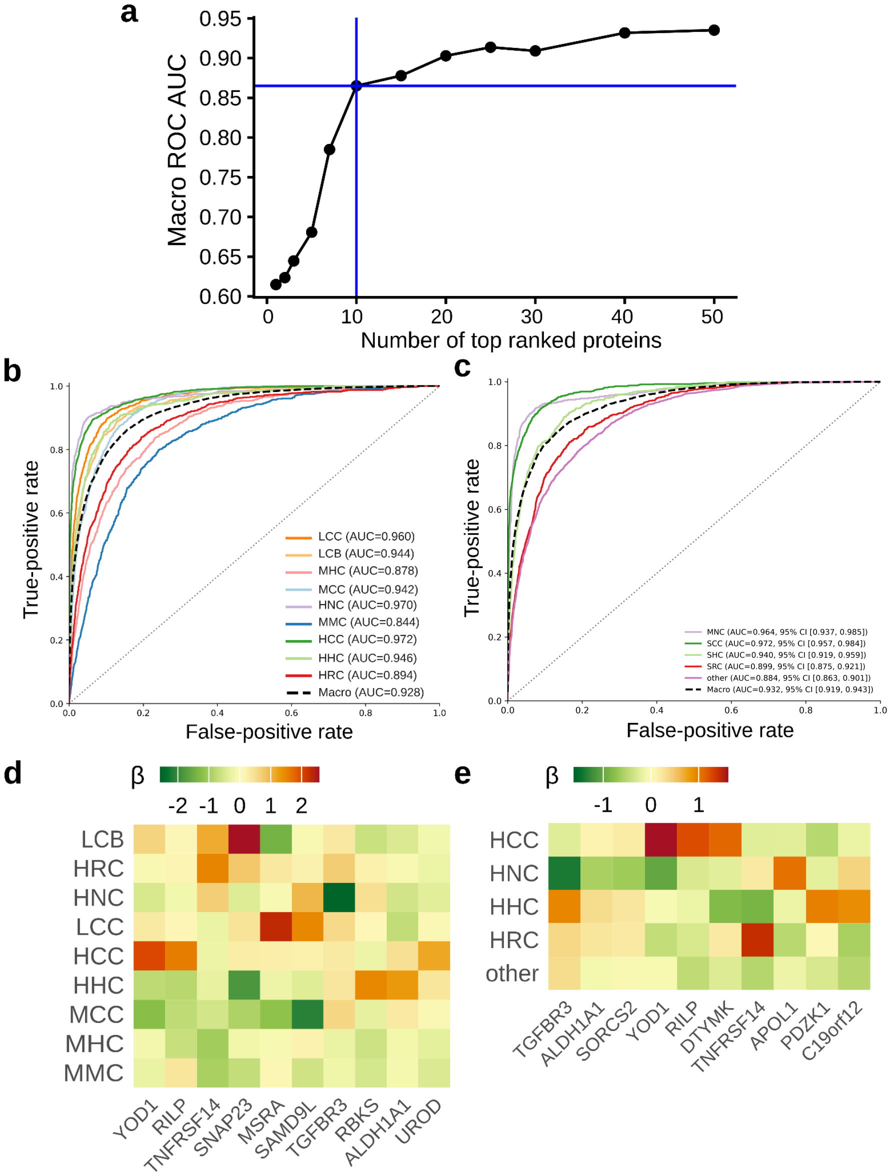



**Suppl. Figure 13. Performance and feature importance of the reduced proteomic classifiers.** (**a**) XGBoost classification performance (based on macro-averaged one-vs-rest ROC AUC) according to the number of top-ranked proteins selected based on the model selection frequency. (**b**) Receiver operating characteristic (ROC) curves for the Logistic Regression classifier of the 9 clusters using the 10-protein panel. (**c**) ROC curves for the

Logistic Regression classifier of the four clusters with strong risks of complications using the 10-protein panel. (**d**) Logistic regression coefficients from the 10-protein panel predicting 9 clusters. (**e**) Logistic regression coefficients from the 10-protein panel predicting 4 clusters with strong risks of complications; $\beta$ – logistic regression coefficient.

**Suppl. Table 5**. Anthropometric and metabolic parameters of the participants from the studied cohorts.

| **Cohort** | **GDS** | | **PLIS** | **UKB** |
| --- | --- | --- | --- | --- |
| **Group** | **CON** | **T2D** | **Whole Cohort** | **Whole Cohort** |
| N (f) | 263 (106) | 809 (276) | 858 (489) | 42920 (23214) |
| Age (years) | 43.3 ± 14.4 | 53.2 ± 10.0 *** | 58.9 ± 10.2 | 56.8 ± 8.2 |
| BMI ($kg/m^2$) | 26.8 ± 4.9 | 31.3 ± 6.1 *** | 30.9 ± 5.9 | 27.4 ± 4.8 |
| HbA1c (%) | 5.2 ± 0.3 | 6.4 ± 1.0 *** | 5.8 ± 0.3 | 5.5 ± 0.6 |
| Fasting glucose (mg/dl) | 83.7 ± 12.4 | 121.7 ± 30.5 *** | 106.7 ± 9.0 | 91.4 ± 18.6[#] |
| M-value (mg/kg/min) | 10.9 ± 3.7 | 6.4 ± 6.5 *** | - | - |
| hsCRP (mg/L) | 1.7 ± 2.2 | 3.8 ± 6.2 *** | - | 2.7 ± 4.5 |
| TG (mg/dl) | 112.7 ± 98.2 | 155.9 ± 96.8 *** | 136.1 ± 81.5 | 154.2 ± 90.6 |
| Liver lipid content (%) | 2.6 ± 4.0 | 9.3 ± 8.6 *** | - | - |
| Fib-4 | 0.96 ± 0.40 | 1.12 ± 0.56 ** | 1.31 ± 0.60 | 1.36 ± 0.67 |
| eGFR ($mL/min/1.73m^2$) | 95.6 ± 14.7 | 88.2 ± 15.5 *** | 97.6 ± 13.9 | 94.5 ± 14.8 |
| Diastolic blood pressure (mmHg) | 81.0 ± 11.0 | 85.1 ± 10.6 *** | 85.5 ± 10.5 | 82.2 ± 10.7 |
| Systolic blood pressure (mmHg) | 130.0 ± 15.1 | 139.7 ± 17.2 *** | 138.8 ± 16.1 | 139.72 ± 19.7 |

Data are shown as mean ± SD; *** adj. $p \leq 0.001$, ** adj. $p \leq 0.01$, T2D vs CON (GDS cohort), Wilcoxon rank sum test. hsCRP – high-sensitivity C-reactive protein; TG – triglycerides; eGFR – estimated glomerular filtration rate; T2D – individuals with T2D; CON – individuals without T2D

[#] - glucose level for fasting time ≥5h

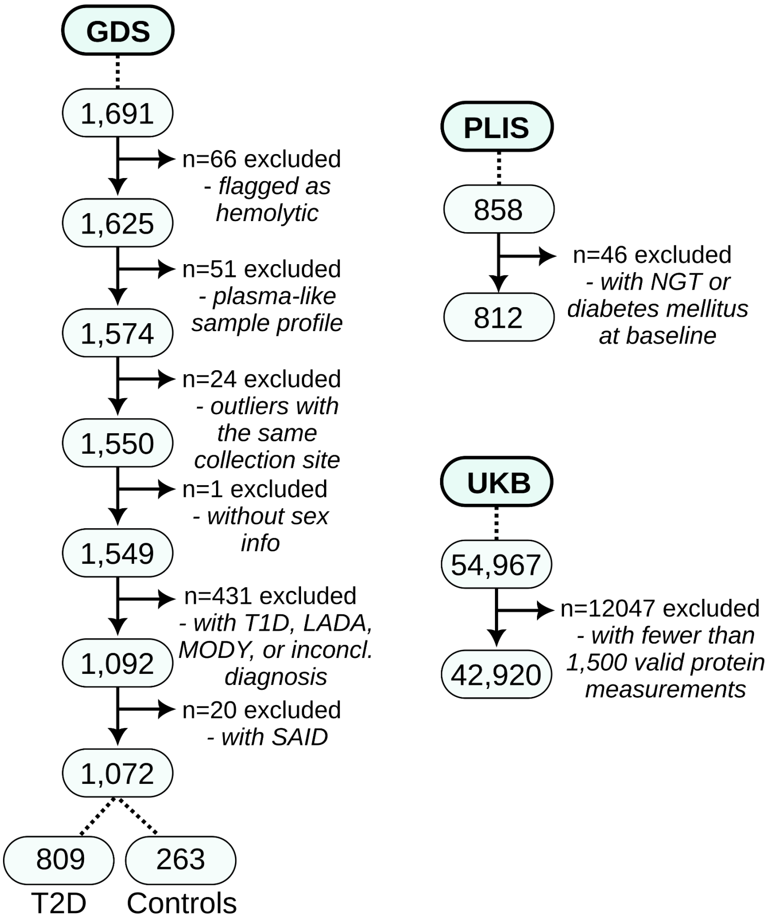


**Suppl. Figure 14. Flow chart for the identification of the participants included in the study for three studied cohorts.** Controls – individuals without T2D; LADA – latent autoimmune diabetes in adults; MODY – maturity onset diabetes of the young; NGT – normal glucose tolerance.

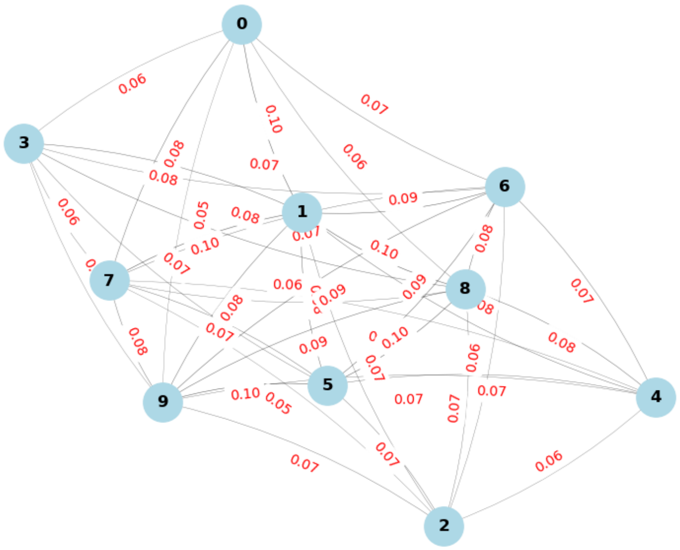


**Suppl. Figure 15. Network of sample sharing between de novo clusters (resolution 1.1).** Each node is a cluster. Edge weights are the symmetrized mean probability that samples originally assigned to one cluster are associated with the other cluster across 10

repeats of Louvain clustering on 70% random subsamples. An edge is drawn only if this shared-assignment rate is ≥ 0.05; thicker edges and numeric labels indicate a higher fraction of samples that the two clusters effectively share (i.e., that are reassigned or co-merged under subsampling).

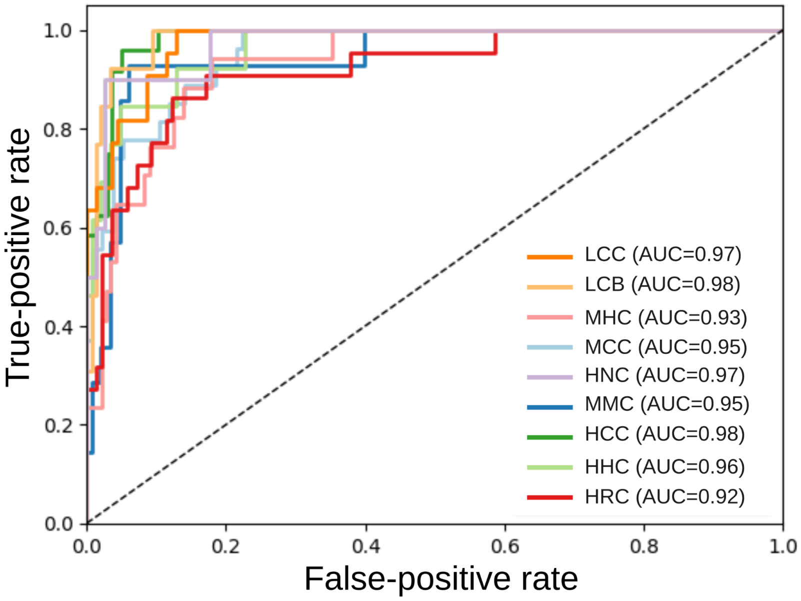


**Suppl. Figure 16. Receiver operating characteristic curves for the XGBoost classifier predicting GDS-derived de novo T2D clusters.** One-vs-rest ROC curves are shown for each of the ten cluster classes using the held-out test set, with class-specific AUC values indicated in the legend. The dashed diagonal line represents chance-level classification. The classifier achieved a weighted multiclass ROC-AUC of 0.96 on the test set.
